# Antibiotic-induced microbial amino acid biosynthesis interferes with intestinal drug absorption

**DOI:** 10.64898/2026.11.28.26369189

**Authors:** Christine Olson, Ethan G. Brown, Skyler Sung, Jasmine Stansil, Kai R. Trepka, Than S. Kyaw, Lindsey M. Pieper-Zapien, Vaibhav Upadhyay, Darren Dumlao, Moriah Sandy, Jacob Brockert, Kyle Spitler, Marina Ferrer Clotas, Marites Consengco, Jessie Turnbaugh, Alessandra Veinbachs, Alexandra B. Nelson, Samuel M. Goldman, Caroline M. Tanner, Peter J. Turnbaugh

**Affiliations:** Department of Microbiology & Immunology, University of California, San Francisco, San Francisco, CA 94143, USA; Weill Institute for Neurosciences, UCSF, San Francisco, CA 94158, USA; Department of Neurology, UCSF, San Francisco, CA 94158, USA; Kavli Institute for Fundamental Neuroscience, UCSF, San Francisco, CA 94158, USA; Aligning Science Across Parkinson’s (ASAP) Collaborative Research Network, Chevy Chase, MD 20815, USA; Department of Gastroenterology, University of California, San Francisco, San Francisco, CA 94143, USA; Division of Occupational, Environmental, and Climate Medicine, University of California, San Francisco, San Francisco, CA, USA; Biohub-San Francisco, San Francisco, CA 94158, USA

## Abstract

Despite the clinical implications of drug-drug interactions (DDIs), their ability to be influenced by the gut microbiome remains unknown. Here, we describe a microbiome-dependent pathway by which the antibiotic rifaximin reduces levodopa (L-dopa) bioavailability, a cornerstone of Parkinson’s disease (PD) treatment. Rifaximin altered the gut microbiota in PD patients and the 6-hydroxydopamine PD mouse model. Rifaximin ameliorated L-dopa-induced dyskinesias, consistent with a microbiota-dependent decrease in circulating L-dopa. Metagenomic and fasting experiments suggest that rifaximin enhances microbial amino acid biosynthesis, thereby increasing amino acids that compete with L-dopa for absorption. Microbial amino acid biosynthesis genes and amino acid levels correspond with increased patient L-dopa dosage. These results link antibiotic-induced shifts in microbial amino acid metabolism to drug absorption, highlighting the microbiome as a consideration in DDIs.

## Main text

Antibiotics and other drugs have complex and far-reaching effects on the human gut microbiome (*1*, *2*). Studies of individual drugs in humans and preclinical models have helped improve understanding of the mechanisms by which drugs affect gut microbial community structure and the downstream consequences for treatment outcomes (*3–5*). However, monotherapy is rare, especially in elderly individuals, who may take more than 5 medications at a time (*6*). Modern drug development routinely accounts for drug-drug interactions at the level of host metabolism and drug transporters; however, these approaches typically ignore the impact of drug-induced microbiome on additional medications.

We sought to address this knowledge gap by conducting paired interventions in humans and mouse models of disease. Parkinson’s Disease (PD) is an ideal context to study these questions due to the increased clinical relevance of drug-drug interactions in elderly individuals, the continued reliance of PD treatment predominantly on a single medication (L-dopa), and the extensive prior data implicating the gut microbiome in L-dopa metabolism (*2*). The gut microbiome contributes to the peripheral metabolism of L-dopa to *m*-tyramine and other metabolites prior to reaching the central nervous system (CNS) (*7–10*). Multiple enzymes in this pathway have been identified and characterized (*7*, *8*), including tyrosine decarboxylase (TyrDC) from *Enterococcus faecalis*, which converts L-dopa to dopamine, and dopamine dehydroxylase (Dadh) from *Eggerthella lenta*, which further metabolizes dopamine to *m*-tyramine (*7*). Increased *tyrDC* gene abundance is associated with decreased plasma L-dopa levels in patients (*11*) and impaired drug efficacy (*12*). Additionally, recent data suggest that catechol-O-methyltransferase (COMT) inhibitors, commonly co-prescribed with L-dopa, increase *tyrDC* abundance, potentially reducing L-dopa bioavailability (*13*). Multiple strategies have been developed to counter these effects, including broad-spectrum antibiotics (*14*), small-molecule inhibitors of TyrDC (*7*, *15*), bacteriophage (*16*), and engineered L-dopa-producing bacteria (*17*).

To test the impact of antibiotic-induced shifts in the human gut microbiome on L-dopa treatment outcomes, we designed and recently completed a randomized controlled trial (RCT) evaluating the oral antibiotic rifaximin (RFX) in people with PD (PwPD; ClinicalTrials.gov NCT03575195). While L-dopa efficacy was not significantly altered by RFX in our per-protocol analysis (Brown *et al.,* in preparation), this study provided a unique opportunity to interrogate the broader effects of RFX on the gut microbiomes of PwPD and additional clinical endpoints. We then reverse-translated these findings into a mouse model of PD and gnotobiotic mice, revealing an unexpected role for gut microbial amino acid biosynthesis in mediating interactions between RFX and L-dopa in PD. Taken together, these results provide *proof-of-concept* for the feasibility and utility of studying the role of the gut microbiome in drug-drug interactions. Furthermore, our work adds to the growing literature emphasizing the broad impacts gut bacterial amino acid biosynthesis and metabolism have on host biology (*18*), which could be harnessed to optimize the treatment of PD and potentially other disease areas.

### Rifaximin alters the gut microbiome of people with Parkinson’s disease

We analyzed longitudinal stool samples from 63 PwPD collected as part of a recently completed RCT, the <u>M</u>icrobiota Intervention to <u>C</u>hange the <u>R</u>esponse <u>o</u>f <u>P</u>arkinson’s <u>D</u>isease (MICRO-PD) trial (ClinicalTrials.gov NCT03575195; see cohort clinical characteristics in **table S1**). Stool samples were collected at three time points: pre-treatment (*t_0_*), 2 weeks post-treatment initiation with either RFX or a placebo control (*t_1_*), and 3-7 weeks after treatment cessation (*t_2_*; **Fig. 1A and fig. S1**). Complementary sequencing methods were used to assess microbial community structure (16S rRNA gene sequencing; 16S-Seq) and gene and pathway abundance (metagenomics; MGS). The resulting datasets encompassed 177 stool samples, 63 patients, 47,115±2,120 16S-Seq reads/sample, and 35±1.6 million MGS reads/sample (Strengthening the Organization and Reporting of Microbiome Studies [STORMS] reporting information **table S2**, per-sample metagenomics read count information **table S3**) (*19*).

**Fig. 1.**
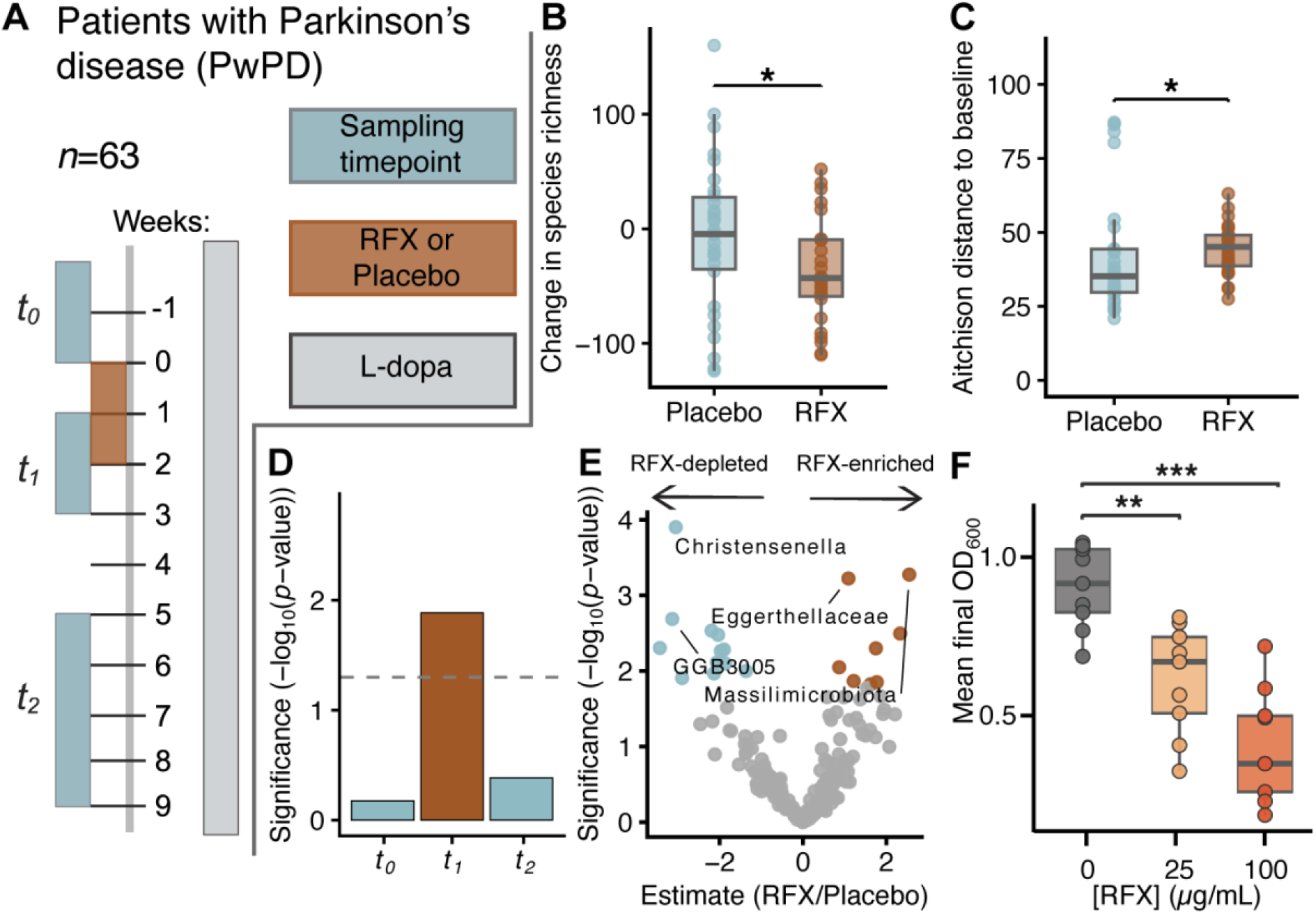
Rifaximin treatment perturbs the gut microbiota for patients with Parkinson’s disease. **(A)** MICRO-PD study design depicting *n*=63 PwPD treated with either placebo or rifaximin (RFX). Patient microbiome samples were collected, and clinical assessments were performed at three timepoints: pre-treatment = *t_0_*, post-treatment initiation = *t_1_*, and after treatment cessation = *t_2_*. (**B)** Change in species richness at *t_1_* relative to *t_0_*. **(C)** Change in Aitchison distance to baseline. (**D)** Significance of treatment-based PERMANOVA testing per timepoint (*t_0_*, *t_1_*, and *t_2_*). (**E)** Identification of RFX-enriched (gold), RFX-depleted (blue), and non-significant (grey) genera using a patient-stratified linear model of center log ratio (CLR) transformed and normalized genera abundance in *t_1_* and *t_0_* samples (FDR<0.2). **(F)** For *n*=9 *t_0_* MICRO-PD stool samples, final optical density (OD_600_) after adding RFX (0, 25, 100 µg/mL) at mid-exponential phase (each point represents the mean final OD_600_ from 3 biological replicates/subject). Growth curves are shown in **fig. S3**. Lines are medians; points are individual samples (B, C, F). Statistics: \**p*<0.05, \*\**p*<0.01, \*\*\**p*<0.001, (B, C) Wilcoxon rank-sum test; (D) PERMANOVA; (E) Linear model for genus-level abundance ∼ treatment (FDR<0.2); (F) 2-way ANOVA w/Sidak’s.

Our metagenomic analysis revealed marked differences in the diversity and structure of the gut microbial community in response to RFX. Microbial richness decreased significantly more in the RFX group than in placebo controls after RFX initiation (**Fig. 1B**). The Shannon diversity index of microbial diversity trended lower but did not reach statistical significance (**fig. S2A**). Microbial community structure was also more perturbed in the RFX-treated patients relative to baseline (**Fig. 1C**). There were no significant differences in gut microbial community structure between groups at the baseline (*t_0_*) or after treatment cessation (*t_2_*) timepoints (**Fig. 1D**). However, there was a significant difference at the mid-point (*t_1_*), representing the acute gut microbial response to RFX treatment (**Fig. 1D**).

Next, we searched for genera that were consistently altered by RFX. In total, 17 bacterial genera were significantly changed by RFX after treatment when compared to placebo (**Fig. 1E**; FDR<0.2, linear model comparing *t_0_* and *t_1_* samples). This included 6 genera that increased and 11 that decreased in response to RFX (**table S4**). All genera that significantly differed by treatment at post-treatment were no longer significantly different at the after-treatment cessation (*t_2_*) timepoint, indicating that RFX-induced changes in the gut microbiome are reversible over the time scale of weeks (**fig. S2B,C**).

We next assessed whether RFX could directly affect the growth of complex microbial communities. Baseline stool samples from 9 PwPD in the MICRO-PD trial were incubated in rich media until mid-exponential phase, at which point we challenged them with vehicle, 25 µg/mL, or 100 µg/mL RFX, revealing a reproducible and dose-dependent suppression of gut microbial growth (**Fig. 1F** and **fig. S3A-C**). These results suggest that the changes in gut microbial diversity and community structure in human subjects are likely due, at least in part, to the direct antimicrobial effect of RFX.

### The mouse gut microbiota is perturbed by rifaximin without impacting bacterial load

To further evaluate whether RFX impacts the gut microbiota under more controlled conditions, we treated conventionally-raised (CONV-R) mice with vehicle, RFX, or a cocktail of broad-spectrum antibiotics for one month [<u>a</u>mpicillin (1g/L), <u>v</u>ancomycin (0.5g/L), <u>n</u>eomycin (1g/L), and <u>m</u>etronidazole (0.5g/L), AVNM]. RFX did not significantly impact colony-forming units (CFUs; *n*=4 independent cages; **Fig. 2A**), 16S gene copy number (**Fig. 2B**, primer sequences in **table S5**), or cecal weight (a marker of microbial colonization levels; **Fig. 2C**). In contrast, AVNM significantly decreased CFUs, 16S gene copy counts, and cecal weight (**Fig. 2A-C**). Thus, unlike AVNM, RFX did not markedly affect overall distal gut microbial colonization.

**Fig. 2.**
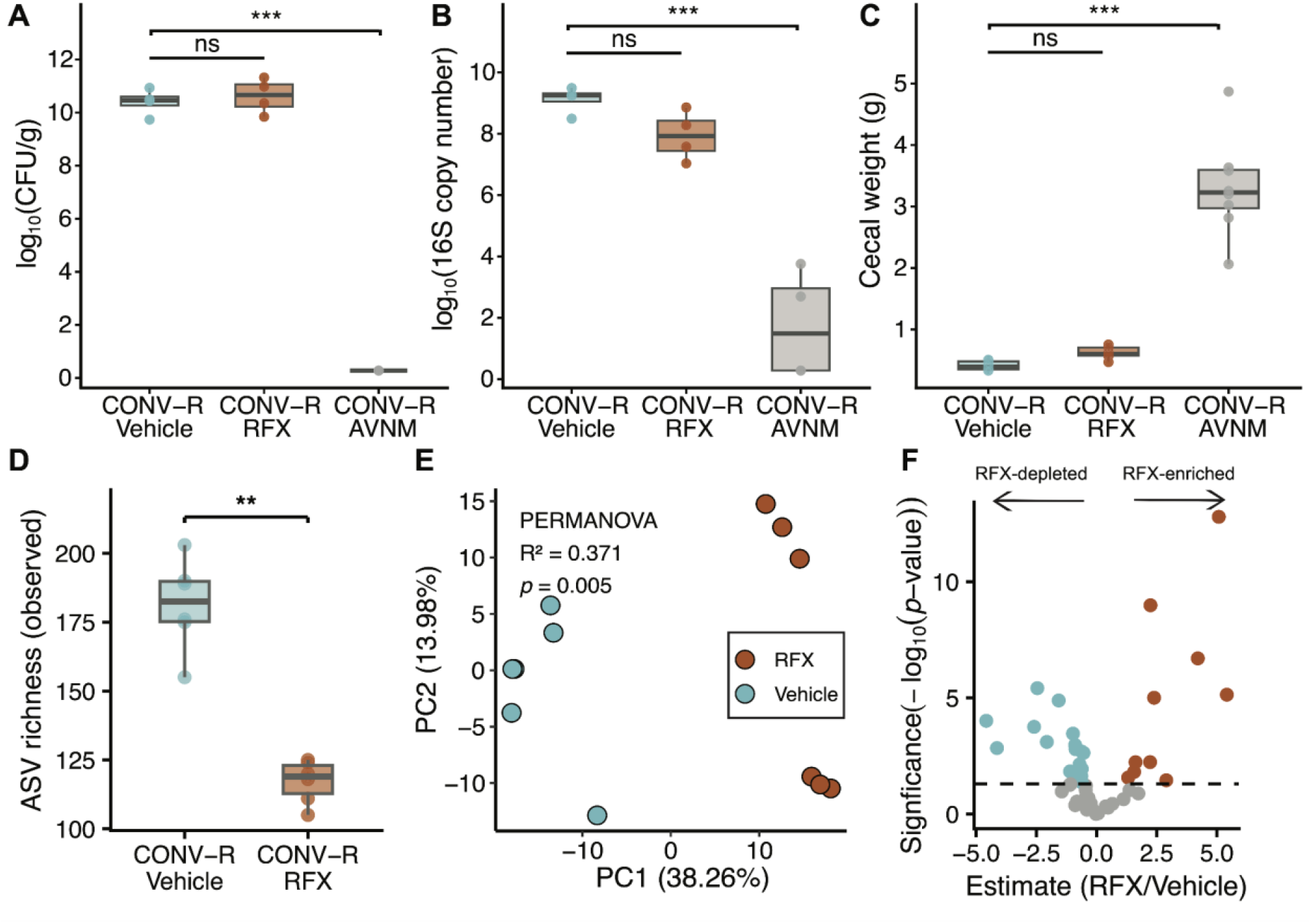
Rifaximin alters gut microbiota composition in mice without significantly impacting gut bacterial load. **(A)** 8-week-old CONV-R mice treated for one month with either vehicle, rifaximin (RFX, [1.2 g/L] in 0.5% hypromellose in autoclaved water), or broad-spectrum antibiotics (AVNM = ampicillin, vancomycin, neomycin, and metronidazole), the anaerobic colony-forming units (CFU) per gram of stool after 24 hours of plating on Brain Heart Infusion (BHI) supplemented with cysteine, hemin, and vitamin K (BHI-CHV) agar plates (n=4 cages/group). **(B)** qPCR for the 16S rRNA gene (n=4 mice/group) for CONV-R Vehicle, CONV-R RFX, and CONV-R AVNM mice. **(C)** Cecal weight (n=6 mice/group) for CONV-R Vehicle, CONV-R RFX, and CONV-R AVNM mice. **(D)** Number of observed ASVs (mean±sem). **(E)** Principal coordinates analysis (CLR-Euclidean distance metric on ASV-level data). **(F)** Volcano plot of differentially abundant taxa: grey (not significant), gold (RFX-enriched), and blue (RFX-depleted). Lines are medians; points are individual samples (A-D). Statistics: n.s.= *p*>0.05, \**p*<0.05, \*\**p*<0.01, \*\*\**p*<0.001, (A-C) 2-way ANOVA w/Sidak’s; (D) Wilcoxon rank-sum test; (E) PERMANOVA; (F) Linear model for genus-level abundance ∼ treatment (FDR<0.2). *n*=4-6 mice/group.

To assess whether RFX still altered gut microbial diversity or community structure, we performed 16S-Seq of stool samples from CONV-R mice treated with either vehicle or RFX for 1 month (*n*=6 samples/group; 7,918±2,246 reads/sample). RFX significantly decreased microbial diversity, as measured by amplicon sequence variant (ASV) richness (**Fig. 2D**). Microbial community structure was also significantly different between RFX-treated mice and vehicle controls (**Fig. 2E**), including a significant increase in 12 genera and a significant decrease in an additional 22 genera (**Fig. 2F** and **table S6**). Notably, both RFX and AVNM significantly decreased the abundance of *E. faecalis* in mice (**fig. S7A**), which the primary species responsible for TyrDC-mediated decarboxylation of L-dopa to dopamine (*7*), suggesting that antibiotic perturbation of the gut microbiota could impact L-dopa pharmacokinetics (PK) and potentially even treatment outcomes.

### Rifaximin impacts L-dopa treatment outcomes in a mouse model of PD

We used the well-established unilateral 6-hydroxydopamine (6-OHDA) mouse model of PD to test the impact of RFX on L-dopa treatment outcomes. The 6-OHDA model shows severe motor deficits and develops L-dopa-induced dyskinesia in response to repeated L-dopa administration (*20*, *21*). For model induction, adult male and female mice were injected with 5 µg 6-OHDA in the left medial forebrain bundle (*22*), followed by treatment with 1.2 g/L oral RFX or vehicle control for a month (*n*=13-17 mice/group, 3 independent experiments; **Fig. 3A**). Mice were maintained on RFX or vehicle for an additional month during which we administered daily L-dopa/benserazide by oral gavage (10/5 mg/kg) with weekly blinded behavioral phenotyping sessions that included open-field behavior and dyskinesia scoring with the Abnormal Involuntary Movement Score (AIMS) (see **Methods**) (*23*).

**Fig. 3.**
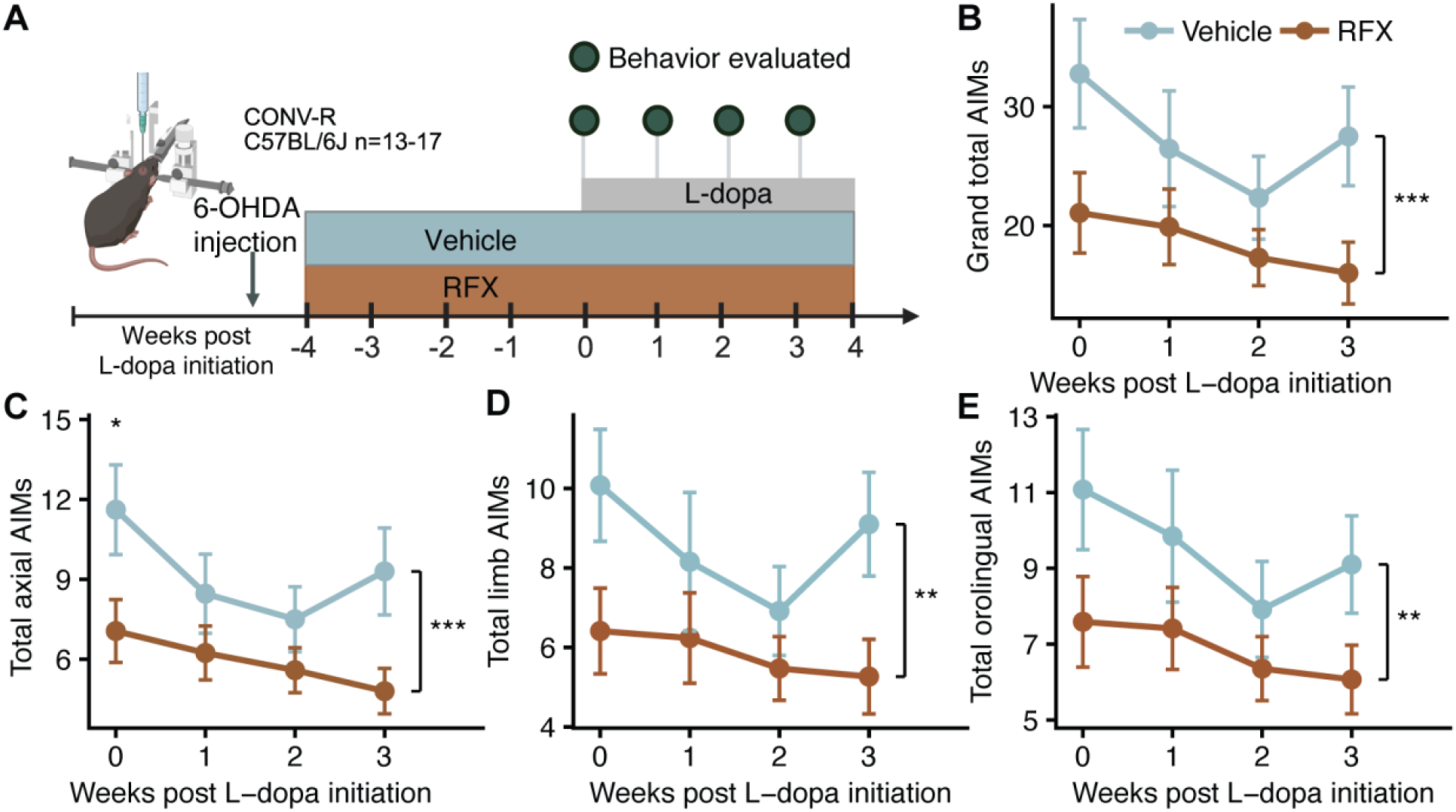
Rifaximin decreases L-dopa-induced abnormal involuntary movements. **(A)** After induction of the 6-hydroxydopamine (6-OHDA) model, mice were treated with vehicle (0.5% hypromellose in autoclaved water) or rifaximin (RFX, 1.2 g/L in 0.5% hypromellose in autoclaved water) for 1 month, followed by daily L-dopa and benserazide oral gavage (10/5 mg/kg, respectively) and weekly blinded behavioral evaluation. **(B)** Total, **(C)** axial, **(D)** limb, and **(E)** orolingual abnormal involuntary movements (AIMs) over time. Values are mean±sem (B-E). Statistics: \**p*<0.05, \*\**p*<0.01, \*\*\**p*<0.001, (B-E) 2-way ANOVA w/Sidak’s. (*n*=13-17 mice/group, 3 independent experiments).

As expected in the 6-OHDA model, oral L-dopa administration triggered increased movement velocity, contralateral rotational behavior, and dyskinesias in control (vehicle-treated) mice (**Fig. S4; Fig. 3**) (*24*, *25*). Chronic RFX significantly modified some of these behavioral phenotypes in the 6-OHDA model. In both groups, average movement velocity (**fig. S4A**) and contralateral rotations (**fig. S4B-D**) were increased by L-dopa administration (*21*, *26*, *27*). Dyskinesia severity, however, was significantly decreased in the RFX group (**Fig. 3B**). Additionally, RFX significantly decreased every component that contributes to the total AIMS score: axial AIMS (**Fig. 3C**), limb AIMS (**Fig. 3D**), and orolingual AIMS (**Fig. 3E**).

Consistent with our analysis of the MICRO-PD clinical trial (**Fig. 1**) and non-surgical mouse model microbiome samples (**Fig. 2**), RFX significantly altered the gut microbiota of 6-OHDA mice (28,642±822 high-quality reads; **figs. S5 and S6**). After RFX treatment, species richness decreased (**fig. S5A**) with a slight trend towards decreased Shannon diversity (**fig. S5B**). Overall microbial community structure was also significantly different between RFX-treated and control mice (**fig. S5C**). Consistent with our results in healthy mice, RFX significantly reduced the *tyrDC*-encoding *E. faecalis* in the 6-OHDA model (**fig. S5D**). Additionally, 16S-Seq analysis of samples collected before and after the stereotaxic injection of 6-OHDA revealed a significant increase in Shannon diversity post-injection (**fig. S6A,B**) and a shift in gut microbial community structure (**fig. S6A,B**), underscoring the bidirectional interactions between this common model of neurodegeneration and the gut microbiota.

### Rifaximin decreases circulating L-dopa levels in the presence of a gut microbiota

Our phenotypic and microbiological data raised an intriguing discrepancy. RFX consistently led to a significant decrease in the levels of the L-dopa-metabolizing bacteria *E. faecalis* in both healthy (**fig. S7A**) and 6-OHDA-treated (**fig. S5D**) mice, which, in theory, should increase L-dopa levels in the brain. However, the decreased AIMS in the 6-OHDA model after RFX treatment (**Fig. 3**) are indicative of lower striatal L-dopa levels (*28*). To resolve this discrepancy, we quantified L-dopa PK in response to RFX treatment.

We found that RFX significantly decreases circulating L-dopa levels in a microbiota-dependent manner. A single oral gavage of L-dopa (10 mg/kg) along with carbidopa (3 mg/kg) to restrict peripheral L-dopa metabolism by mouse enzymes was administered to CONV-R and germ-free (GF) adult C57BL/6J mice (*n*=6-8 mice/group; 2 independent experiments). RFX significantly decreased circulating L-dopa levels in CONV-R mice (**Fig. 4A**), including a lower area under the curve (**Fig. 4B**) and lower peak drug levels (**Fig. 4C**). The time to reach the maximum drug level (T_max_) did not differ significantly between treatment groups (Wilcoxon rank-sum test, *p* value > 0.05 for both CONV-R and GF mice). Remarkably, all of these RFX-induced effects were lost in the absence of a microbiota, with no significant differences in GF mice, indicating a microbiota-dependent mechanism that impairs drug absorption (**Fig. 4D-F**).

**Fig. 4.**
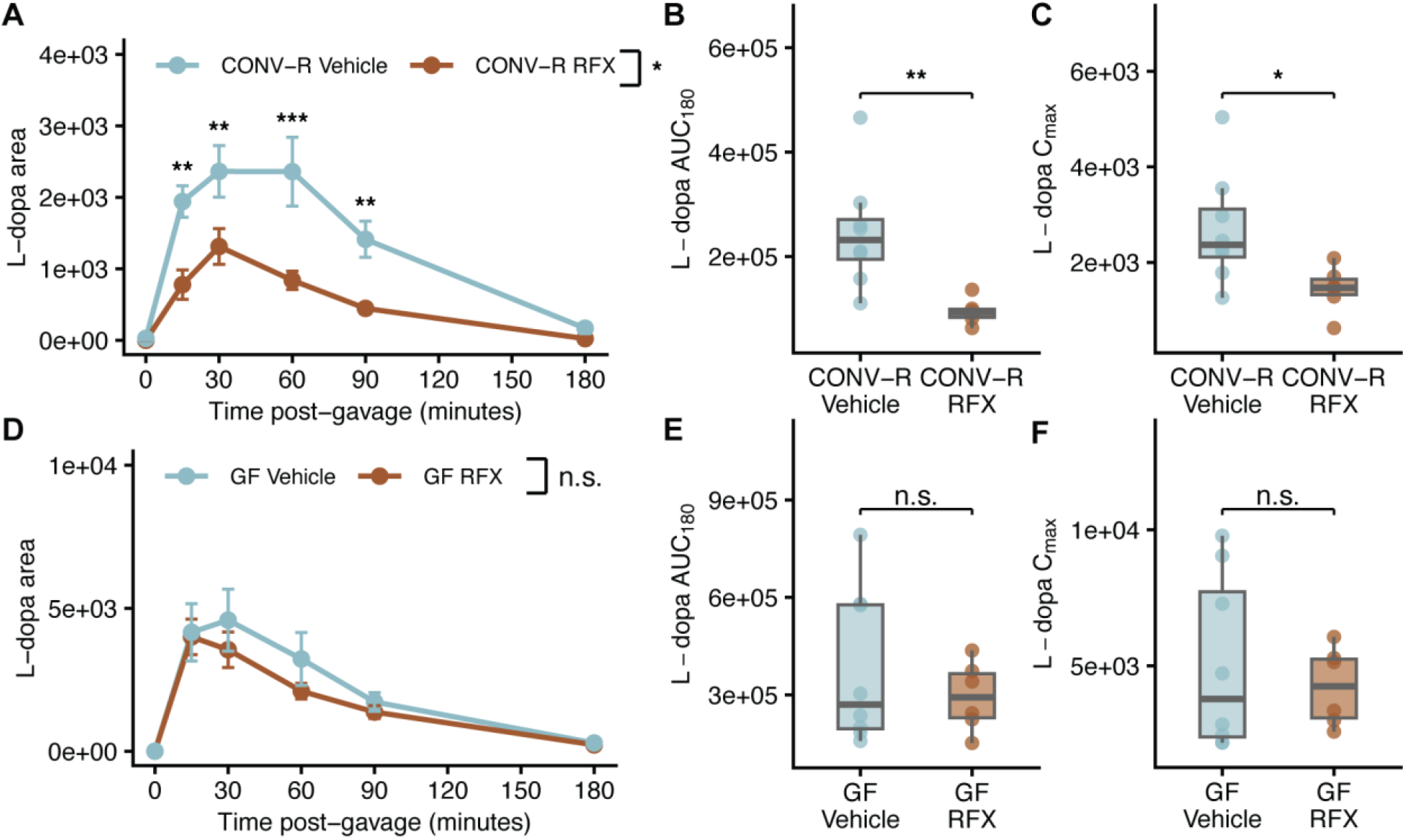
Rifaximin blocks L-dopa absorption in colonized mice. Mice that were CONV-R or GF were treated with vehicle (0.5% hypromellose in autoclaved water), rifaximin (RFX, [1.2 g/L] in 0.5% hypromellose in autoclaved water) for one month prior to oral gavage of L-dopa(phenyl-d_3_)/carbidopa (10/3 mg/kg, respectively), followed by tail vein blood collection. **(A)** CONV-R pharmacokinetic curve of L-dopa(phenyl-d_3_) peak area over time after oral gavage. **(B)** CONV-R area under the curve of 180 minutes of L-dopa(phenyl-d_3_) sampling post-gavage (AUC_180_). **(C)** CONV-R maximum L-dopa(phenyl-d_3_) concentration (C_max_). **(D)** GF pharmacokinetic curve of L-dopa(phenyl-d_3_) peak area over time after oral gavage. **(E)** GF area under the curve of 180 minutes of L-dopa(phenyl-d_3_) sampling post-gavage (AUC_180_). **(F)** GF maximum L-dopa(phenyl-d_3_) concentration (C_max_). Values are mean±sem (A,D) or median (B,C,E,F). Statistics: n.s.= *p*>0.05, \**p*<0.05, \*\**p*<0.01, \*\*\**p*<0.001, (A,D) 2-way ANOVA w/Sidak’s; (B,C,E,F) Student’s *t* test (*n*=6-8 mice/group, 2 independent experiments).

To gain mechanistic insight, we first considered well-established microbiota-dependent phenotypes, including host body weight, transit time, and gene expression. Mouse weight (**fig. S7B**) and pellet production (**fig. S7C**) were not impacted by RFX. Bulk RNA sequencing (RNA-seq) analysis of the small intestine and liver of CONV-R, GF, and conventionalized (CONV-D or ex-GF) mice revealed that RFX impacted host gene expression in a microbiota-dependent manner; however, none of the differentially expressed genes were clearly relevant to L-dopa PK (see **Supplementary Results**). We also evaluated the potential impact of RFX on the expression of bacterial *tyrDC,* inspired by prior literature suggesting that *E. faecalis* upregulates this gene in response to stress (*29*). As expected, RFX significantly increased *tyrDC* expression during *in vitro* growth (**fig. S8A**) and in monocolonized mice (**fig. S8B**); however, L-dopa levels were unaffected in monocolonized mice (**fig. S8C**).

### Rifaximin enhances gut microbial amino acid biosynthesis in mice

Given the lack of any clear impact of RFX on the known mechanisms through which the gut microbiome can control L-dopa levels, we took an unbiased hypothesis-generating approach. We performed metagenomic sequencing on stool samples collected from CONV-R mice treated with RFX or vehicle (*n*=4 mice/group; 21.68±5.03 million high-quality reads/sample). Notably, metabolic pathway abundance was significantly different between RFX and vehicle-treated mice (**Fig. 5A**). The most enriched MetaCyc superpathway in response to RFX was “amino acid biosynthesis” (**Fig. 5B**). RFX increased the abundance of eight different MetaCyc pathways within the superpathway classification of amino acid biosynthesis: L-Arginine, L-Tyrosine, L-Asparagine, L-Phenylalanine, L-Methionine, branched chain amino acids, and two isoleucine biosynthesis pathways (**Fig. 5C**). Taken together, these results prompted us to hypothesize that RFX increases the microbial biosynthesis of amino acids.

**Fig. 5.**
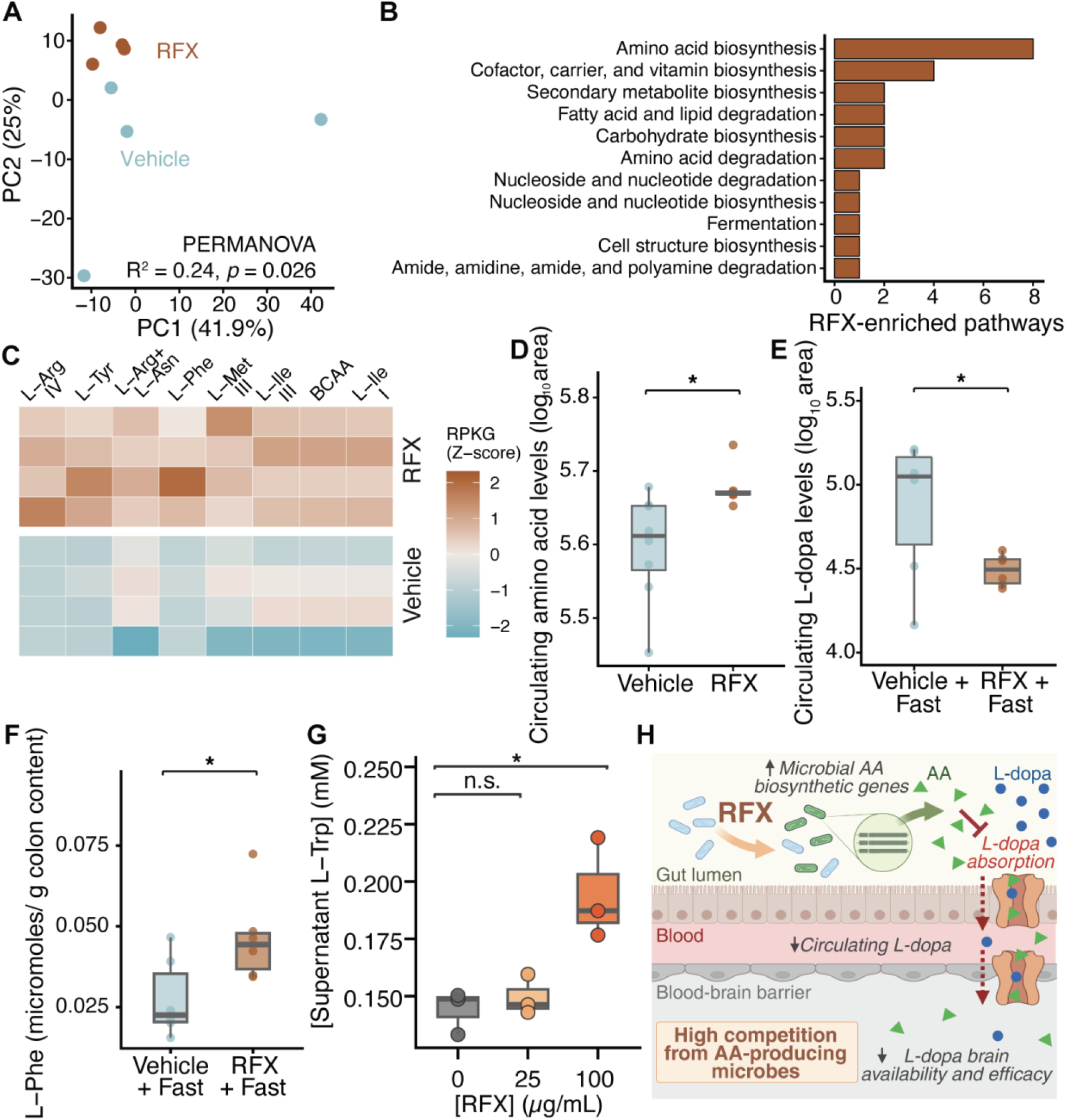
Rifaximin increases the abundance of amino acid biosynthesis genes and circulating amino acids. **(A)** PERMANOVA for treatment in CLR-abundance pathway-level metagenomic sequencing data collected from 8-week-old CONV-R mice (*n*=4 mice/group) treated with vehicle, rifaximin (RFX, (1.2 g/L) in 0.5% hypromellose in autoclaved water) for one month. **(B)** Superpathways enriched by RFX treatment. **(C)** Amino acid biosynthesis pathways enriched by RFX treatment. **(D)** Circulating amino acid levels in RFX and vehicle-treated animals (*n*=7-8 mice/group). **(E)** The abundance of circulating L-dopa after fasting for RFX and vehicle-treated animals (n=6 mice/group). **(F)** Phenylalanine concentrations for colon contents collected from fasted CONV-R mice treated with either RFX or vehicle (*n*=6 mice/group). **(G)** Endpoint L-Tryptophan concentrations after RFX challenge (*n*=3 biological replicates/dose from a representative baseline sample). **(H)** Diagram of the hypothesis that gut bacterial amino acid biosynthesis increases after RFX treatment, providing a source of L-dopa transport competition, reducing bioavailability and efficacy of L-dopa (diagram made with BioRender). Lines are medians; points are individual samples (D-F) or wells (G). Statistics: n.s.= *p*>0.05, \**p*<0.05, (A) PERMANOVA; (D-F) Wilcoxon rank-sum test; (G) 2-way ANOVA w/Sidak’s.

To test this hypothesis, we performed untargeted metabolomics on whole-blood samples collected from CONV-R mice treated with RFX or vehicle (*n*=7-8 mice/group). A total of 16 features were enriched for RFX-treated animals relative to vehicle, including RFX itself (**fig. S9A-B, table S7**). Other enriched blood metabolites after RFX treatment included 3-hydroxycinnamic acid, hypoxanthine, xanthine, inosine 5’-monophosphate, and adenosine 5’-monophosphate (**table S7**). Notably, the relative abundance of all detected circulating amino acids was significantly higher for RFX-treated mice compared with vehicle-treated controls (**Fig. 5D**), consistent with our metagenomic analyses.

Next, we conducted a fasting experiment to rule out dietary contributions to the overall amino acid profile. CONV-R mice treated with RFX or placebo were fasted for 4 hours, then orally gavaged with L-dopa and carbidopa, and longitudinal tail blood samples were collected for pharmacokinetics. After fasting, RFX inhibited peak L-dopa absorption at 30 minutes post-gavage (**Fig. 5E**), similar to the original experiment in non-fasted animals (**Figs. 4A-C**). We also collected colon contents from all mice after pharmacokinetic experiments and performed targeted mass spectrometry to determine whether RFX treatment directly influenced amino acid concentrations during fasting. RFX-treated animals that were fasted had significantly higher colonic L-Phenylalanine concentrations than vehicle-treated, fasted animals (**Fig. 5F**). Finally, we revisited the samples from our *ex vivo* incubations, revealing that RFX significantly increased L-Tryptophan concentrations (**Fig. 5G**). Taken together, these data support a working model (**Fig. 5H**) in which RFX-induced shifts in gut bacterial metabolism interfere with L-dopa absorption by increasing the concentration of microbial amino acids that compete for absorption via the same transporters.

### Microbial amino acid genes and amino acid levels discriminate L-dopa response and dosage in patients

We revisited the data from our clinical trial to assess the translational relevance of our findings. In contrast to the clear RFX-induced shifts in the mouse gut microbiome (**Figs. 5A-C**), the abundance of metabolic pathways in the human gut microbiome was not markedly altered by RFX (**fig. S10**). Despite the lack of a clear RFX-induced shift, we still observed marked changes in L-dopa efficacy over the course of our study, providing an opportunity to test whether the mechanistic insights from mice (**Fig. 5H**) would translate to humans, independent of antibiotic administration.

We defined L-dopa improvers as PwPD who decreased ≥1 hour in symptom OFF time (*30*). As expected, L-dopa improvers experienced a significant decrease in OFF time compared with non-improvers (**Fig. 6A**). This analysis revealed that the minority of individuals (20.3%, 11/54 subjects) improved meaningfully between *t_1_* and *t_0_*. Improver status was not explained by treatment arm, L-dopa dose, or other clinical metadata, although improver status was significantly associated with Movement Disorder Society Unified Parkinson’s Disease Rating Scale (MDS-UPDRS) part 1, which assesses non-motor symptoms of Parkinson’s disease (in addition to age, sex, and other variables) (Wilcoxon rank-sum test, *p*-value cutoff of 0.05). We evaluated whether changes in the abundance of microbial gene families (KEGG orthologous groups, KOs) from the prior timepoint (either after treatment or after treatment cessation) were associated with changes in OFF time (**Fig. 6B**). Changes in 230 genes are associated with the change in OFF time, with 168 genes increasing with OFF time and 62 decreasing with OFF time (**Fig. 6B, table S8**). We observed a higher count of KOs in amino acid biosynthesis pathways associated with increased OFF time in patients than with decreased counts (**Fig. 6C**). Amino acid biosynthesis KOs were associated with increased OFF time when compared with other genes (Fisher’s exact test *p*-value = 2.1e-05) (**Fig. 6D**).

**Fig. 6.**
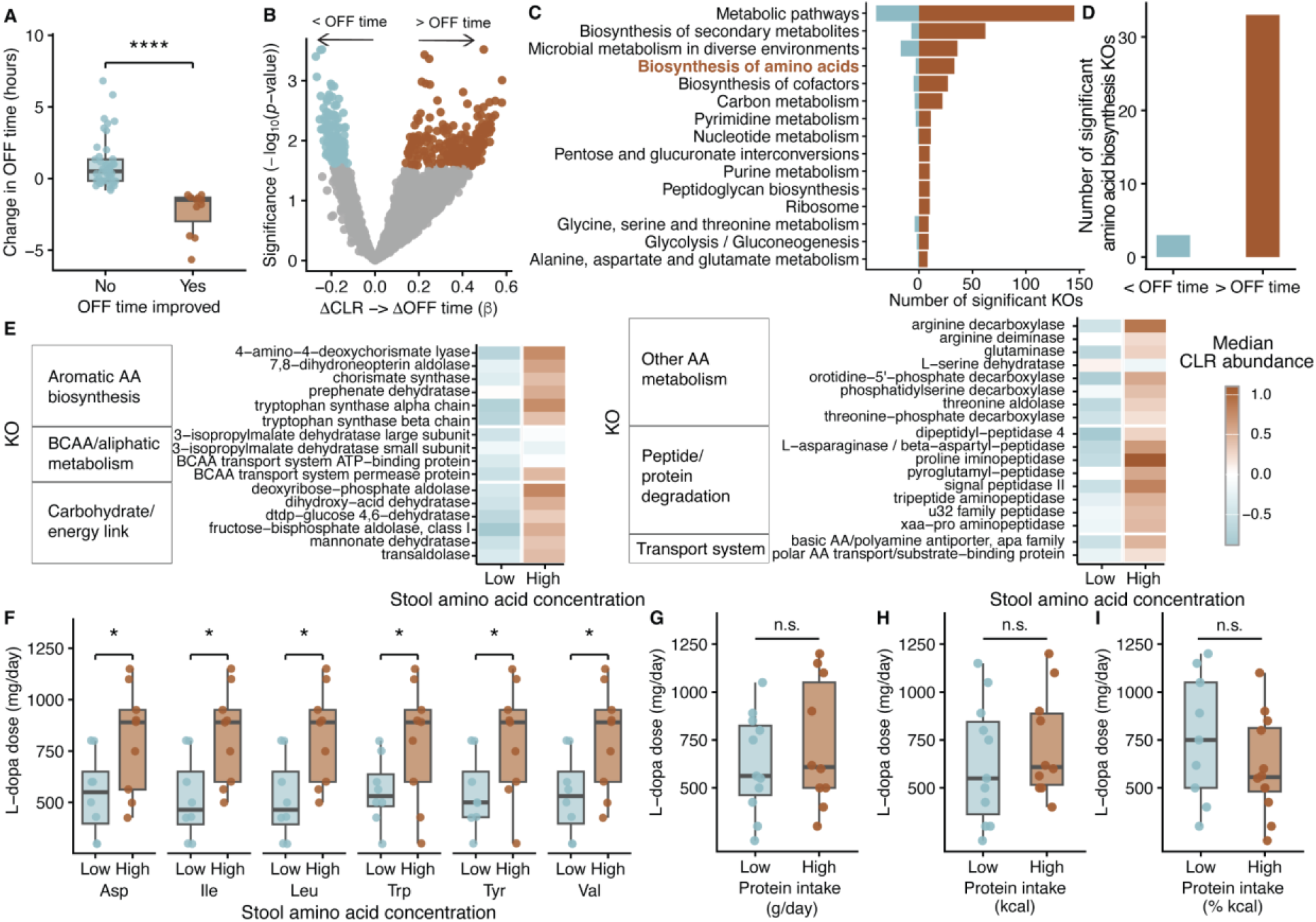
Gut microbial functional capacity is associated with L-dopa efficacy and stool amino acid concentrations. **(A)** For 54 PwPD, the change in OFF time from baseline (*t_0_*) to post-treatment initiation (*t_1_*) for patients who improved (decrease in OFF ≥ 1 hour, “improvers”) versus patients who did not improve in OFF time (“non-improvers”) **(B)** Volcano from linear model accounting for change in the center-log ratio abundance of KEGG orthologs (KOs) for the prior sampling timepoint ∼ change in OFF time from that time point (in hours). Orange points signify KOs associated with increased OFF time; blue points signify KOs associated with decreased OFF time; and grey points signify KOs that were not significant in the model, adjusting for age and sex, with the patient as a random variable. Colored points are *p* < 0.05. **(C)** Count of KOs attributed to each pathway, where blue are counts of KOs associated with decreased OFF time, and orange are counts of KOs associated with increased OFF time. **(D)** Count of KOs that were significant by the model in (B) and associated with increased OFF time or decreased OFF time for the amino acid biosynthesis pathway. **(E)** Higher stool amino acid concentrations are associated with enrichments in microbial KEGG orthologs involved in amino acid metabolism. **(F)** For 24 baseline stool samples from the MICRO-PD trial, the difference in L-dopa dose (mg/day) between samples with higher than median or lower than median concentrations of the following amino acids: asparagine, isoleucine, leucine, tryptophan, tyrosine, and valine. **(G)** Association between higher than median baseline protein intake (g) and L-dopa dose (mg/day). **(H)** Association between higher than median baseline protein intake (kcal) and L-dopa dose (mg/day). (**I)** Association between higher than median baseline protein intake (% kcal) and L-dopa dose (mg/day). Lines are medians; points are individual samples (A, F, G, H, I). Statistics: n.s.= *p*>0.05, \**p*<0.05, \*\*\*\**p*<0.0001, (A, F, G, H, I) Wilcoxon rank-sum test; (B) Linear model for change in abundance of KEGG orthologs ∼ change in OFF time, accounting for age and sex; (E) Selected amino acid KO pathways where the false discovery rate (FDR) < 0.2 for Wilcoxon rank-sum test comparing high versus low baseline stool amino acid concentration.

To provide complementary information about amino acid levels, we quantified amino acid concentrations in baseline MICRO-PD stool samples using targeted metabolomics. Samples with high levels of amino acids exhibited an increased abundance of amino acid-related gut microbial gene families (**Fig. 6E**), supporting the expected role for the gut microbiome in determining amino acid levels in the distal gut. However, stool amino acid levels were not significantly associated with OFF time improver status (Wilcoxon rank-sum test, *p* > 0.05), consistent with a greater role of amino acid levels in the small intestine (the site of L-dopa absorption).

Finally, we evaluated L-dopa daily dosage for associations with stool amino acids, revealing that 6 amino acids (L-Isoleucine, L-Leucine, L-Asparagine, L-Tyrosine, L-Valine, and L-Tryptophan) in baseline fecal samples were significantly higher for PwPD with increased L-dopa daily dosage (**Fig. 6F**). In contrast, there was no detectable association between dietary protein intake (grams/day, kcal, or % kcal) at *t_0_* versus L-dopa daily dosage (**Fig. 6G-I**). L-dopa dosage was also not significantly associated with overall disease burden, as measured by the MDS-UPDRS total score obtained during the OFF stage (Spearman’s rank correlation, *p* > 0.05).

## Discussion

Our results support a microbiome-dependent model for drug-drug interactions between RFX and L-dopa (**Fig. 5H**). RFX, by remodeling the gut microbiota, increases the abundance of gut microbial amino acid biosynthetic genes, thereby increasing luminal amino acid concentrations, which we propose competitively inhibit L-dopa absorption. Together, our human PwPD and mouse model data suggest that antibiotic-induced shifts in gut microbial pathway abundance can influence drug efficacy independent of changes in microbial drug metabolism. Using a combination of observational human studies, *ex vivo* culturing of human microbiome samples, and *in vivo* experiments, our study suggests a broader biological principle: that gut microbial perturbation can impact the absorption of unrelated drugs.

Prior work evaluating how the gut microbiome influences L-dopa bioavailability has mainly focused on direct gut bacterial metabolism via *tyrDC* and other enzymes that metabolize L-dopa, potentially reducing the fraction that reaches the brain (*31–34*). A recent study evaluating catechol-O-methyltransferase (COMT) inhibitors found that co-administration of COMT inhibitors and L-dopa increased the abundance of *tyrDC* (*35*). However, while one study reported a significant association between *tyrDC* and L-dopa pharmacokinetics, another study found no correlation between *tyrDC* abundance and L-dopa pharmacokinetics in PwPD, raising the question of an alternative explanation for the high degree of patient variability in efficacy (*36*, *37*). Our studies emphasize that the impact of the gut microbiome on L-dopa PK extends beyond direct drug metabolism via TyrDC, influencing drug absorption by altering the concentration of amino acids with the gut lumen.

Broad-spectrum antibiotics remodel gut microbial function and diversity simply through widespread depletion. These changes can be long-lasting, with the usage of clindamycin, fluoroquinolones, and flucloxacillin associated with 10% of gut microbial species altered even 4-8 years after antibiotic administration (*38*). While antibiotics are a well-known example of drugs that alter the gut microbiome, non-antibiotic medications can also directly influence gut bacterial composition and function (*39*). Among PD treatments beyond L-dopa, the COMT inhibitor entacapone was recently found to disrupt iron homeostasis in the gut microbiome (*40*). These findings highlight that drug-microbiome interactions in PD may have unintended consequences for therapeutics like L-dopa, which remains the gold-standard treatment for Parkinson’s disease (*41*, *42*). This is particularly relevant for PwPD, as 40% of patients experience polypharmacy, defined as taking at least 5 medications simultaneously (*43*). In the context of the gut microbiome, the high prevalence of polypharmacy in the PD population suggests that drug-microbiome interactions are unlikely to occur in isolation; drug-drug interactions may instead compound or have unexpected consequences through the complex gut microbial ecosystem.

As an antibiotic, RFX did not dramatically deplete overall microbial colonization level or decrease the abundance of microbial metabolites, as would be expected with broad-spectrum antibiotics (**Fig. 2A-B, fig. S9A**). In contrast, we found that RFX treatment enriched microbial amino acid biosynthesis and increased amino acid abundance in mice, indicating that, in some cases, antibiotics can counterintuitively increase metabolites produced by the gut microbiome rather than consistently deplete metabolite pools. Notably, prior work on streptomycin has also revealed increased L-Tyrosine and L-Tryptophan in mouse stool (*44*), potentially suggesting a broader impact of multiple antibiotics on amino acid metabolism, biosynthesis, or absorption.

Free amino acids from dietary protein inhibit L-dopa efficacy by competing for shared transporters in the intestine and at the blood-brain barrier (*45*). Our data suggest that amino acids sourced from the gut microbiome represent an additional endogenous source of L-dopa transport competition independent of dietary consumption. This is supported by both our fasting data, where after chow removal, RFX still inhibited circulating L-dopa after oral gavage (**Fig. 5E**), as well as our RNA sequencing data highlighting that in the small intestine, the primary site of L-dopa absorption, transporter expression levels were unchanged by colonization status or RFX treatment (**table S10-S15**) (*46*). Additionally, in the absence of the gut microbiome, RFX did not significantly impact L-dopa concentrations (**Fig. 4D**). The mechanism of RFX-induced reductions in L-dopa concentration, therefore, does not seem likely to occur through changes in host barrier transporter expression, consistent with substrates from the gut microbiome increasing transport competition.

Our study contains several limitations. First, transport competition for either the intestinal transporters (b^0,+^AT1-rBAT on the apical side and TAT1 on the basolateral side) or the blood-brain barrier transporter (LAT1) was not directly measured at the intestinal barrier or in cell lines (*47*, *48*). Second, metagenomics is an indirect measure of increased amino acid biosynthesis (**Fig. 5B-C**), which could be addressed through stable isotope tracing experiments or other related methods. Third, and perhaps most importantly, while our data provides support for the translational relevance of gut microbial amino acid biosynthesis, it remains unclear why RFX had a more modest effect on the human gut microbiome related to the pronounced effects observed in mice. By design, we used a comparable RFX dose in humans and mice (see *Methods*); however, differences in RFX duration (2 weeks in MICRO-PD; 4 weeks in mice) or dosing formulation (oral capsules vs. drinking water) could have been factors. More likely, the marked baseline variation in disease severity, treatment history, and microbiome composition observed in PwPD could have limited our power to detect consistent effects of RFX treatment, emphasizing the need for additional studies in larger and more well-controlled cohorts.

Regardless, our ability to mine longitudinal trends in treatment outcomes coupled to metagenomic analysis revealed an unexpected role for the gut microbiome in mediating drug-drug interactions through the antibiotic-induced overproduction of metabolites that compete for intestinal drug absorption. Many other orally administered drugs share transporters with endogenous host compounds, and our findings extend this to suggest that microbially produced compounds contribute to metabolite pools that interfere with drug transport and efficacy. Other orally-administered drugs, such as amino acid and nucleoside analogs, gabapentin, and baclofen, rely on similar transporters, and transport of these drugs can be inhibited by increased amino acid levels (*49–53*). Our findings raise the question of whether the gut microbiome contributes to analogous compounds in the intestine, which could more broadly influence the bioavailability of other drugs, independent of direct microbial metabolism. Finally, these results highlight that careful consideration of the gut microbiome as a factor in drug-drug interactions will yield a better understanding of variability in drug response among patients.

## Data Availability

All data produced in the present study are available upon reasonable request to the authors.

## Acknowledgements

We are indebted to the other members of the Turnbaugh laboratory and the UCSF Benioff Center for Microbiome Medicine for helpful discussions. This work was made possible by core infrastructure, including the Wynton compute cluster, the UCSF Gnotobiotics Core, the UCSF Quantitative Metabolite Analysis Center, the UCSF Center for Advanced Technology (CAT), and the BioHub-San Francisco. We acknowledge the use of GPT 5.5 (OpenAI, ChatGPT), Gemini 3.1 Pro (Google, Gemini), and Sonnet 5 (Anthropic, Claude) for code troubleshooting, simplification, and modification, as well as for text feedback.

## Author contributions

### Conceptualization

CAO, PJT

### Methodology

CAO, DD, MS, JB, KS, ABN, PJT

### Investigation

CAO, EGB, SS, JS, KRT, TSK, LMPZ, VU, DD, MS, JB, KS, MFC, MC, JT, AV, ABN, SMG, CMT

### Formal analysis

CAO

### Resources

DD, MS, JB, KS, MFC, MC, JT, ABN

### Visualization

CAO

### Funding acquisition

CAO, EGB, ABN, SMG, CMT, PJT

### Project administration

CAO

### Supervision

ABN, CMT, PJT

### Writing – original draft

CAO, SS, PJT

### Writing – review & editing

All authors

### Data, code, and materials availability

All data are available in the main text or the supplementary materials. Code is available on the turnbaughlab GitHub repository available at TBD. Sequencing data is available in the NCBI database under accession TBD.

### Supplementary Materials

**Materials and Methods**

**Figs. S1 to S11**

**Tables S1 to S17**

## Supplementary Materials for

### Antibiotic-induced microbial amino acid biosynthesis interferes with intestinal drug absorption

Christine Olson, Ethan G. Brown, Skyler Sung, Jasmine Stansil, Kai R. Trepka, Than S. Kyaw, Lindsey M. Pieper-Zapien, Vaibhav Upadhyay, Darren Dumlao, Moriah Sandy, Jacob Brockert, Kyle Spitler, Marina Ferrer Clotas, Marites Consengco, Jessie Turnbaugh, Alessandra Veinbachs, Alexandra B. Nelson, Samuel M. Goldman, Caroline M. Tanner, Peter J. Turnbaugh

**The PDF file includes:**

**Supplementary Results**

**Materials and Methods**

**Figs. S1 to S11**

**Supplementary References**

**Other Supplementary Materials for this manuscript include the following:**

**Tables S1 to S17**

## Supplementary Results

### The impact of rifaximin on host gene expression depends on microbial colonization

Given the well-established role of the gut microbiota in controlling host gene expression (*1–3*), we hypothesized that RFX-dependent shifts in the gut microbiota could alter the expression of intestinal drug transporters and/or enzymes critical for the first-pass metabolism and absorption of L-dopa. To test this hypothesis, we performed RNA sequencing (RNA-seq) on the small intestine and liver of conventionally-raised (CONV-R), germ-free (GF), and conventionalized (CONV-D or ex-GF) adult male C57BL/6J mice (**table S9**). Mice were randomized to RFX or vehicle for one month prior to euthanasia (*n*=3 mice per colonization/treatment group; 60.73±9.45 million reads/sample, 62.93±0.87% assigned reads) (**table S9**).

The impact of RFX on host gene expression varied depending on colonization status. In the small intestine, we detected 10 differentially expressed genes (DEGs; FDR<0.1 and |log_2_ fold change| > 1) in CONV-R mice, compared to 57 for GF, and 68 for CONV-D animals (**table S10**). In the liver, we detected 14 DEGs in CONV-R mice, 77 in GF mice, and 16 in CONV-D mice (**table S11**). Across all colonization groups and tissues, no genes altered by RFX showed overlap (**tables S10** and **S11**).

We initially focused on the 10 DEGs altered by RFX in the small intestines of CONV-R mice, as this colonization group previously exhibited significant differences in both L-dopa outcomes and pharmacokinetics (**Fig. 3, Fig. 4**). However, none of these genes were obviously related to L-dopa with 5/10 related to immunoglobulins (**table S10**). Consistent with these results, pathway enrichment analysis revealed that RFX-induced genes were significantly enriched for B-cell, lymphoid program, and immunoglobulin pathways (**table S12**). In the liver, the 14 genes altered by RFX for CONV-R mice were enriched for retinoic acid metabolism, hormone metabolism, and xenobiotic catabolic processes, including a decrease in several cytochrome enzymes (Cyp3a11, Cyp2c55, Cyp3a44, and Cyp3a41a; **fig. S11A-D, table S11,S13**). While these data suggest an unexpected effect of RFX on intestinal immunity and hepatic metabolism, the potential relevance of these genes for L-dopa PK remained unclear.

We also took a candidate-based approach, evaluating all published mammalian genes involved in L-dopa metabolism (Comt, Ddc) and transport (including Slc3a1 and Slc7a9, which form a complex that constitutes the main intestinal L-dopa transporter, rBAT/b^(0,+)^AT) (*4*, *5*). However, none of these genes were significantly altered by RFX (**table S10, S11**). Notably, we reproduced published literature indicating a role for the gut microbiota in the small intestinal expression of xenobiotic metabolism genes Cyp2c38, Cyp4b, and Sult1d1, which were significantly up-regulated in GF mice relative to CONV-R mice (**fig. S11E-H, table S14,S15**) (*6*). Taken together, these results indicate that RFX acts downstream of transcriptional activity, prompting us to consider the role of microbial metabolism in altering host enzymatic or transporter function.

## Materials and Methods

### Clinical study design

Microbiota Intervention to Change the Response of Parkinson’s Disease (MICRO-PD; ClinicalTrials.gov Identifier: NCT03575195) was a randomized, interventional clinical trial conducted at UCSF between July 2019 and June 2025. All participants provided written informed consent, and the protocol was approved by the UCSF Institutional Review Board (IRB #17-22841). Eligible participants were adults with PD who were clinically stable on L-dopa therapy but experienced motor fluctuations. Key exclusion criteria were recent antibiotic or probiotic use, chronic gastrointestinal disease, and pregnancy. Participants were recruited without monetary compensation. RFX was administered orally at 275 mg 3x/day (TID) during week 1, followed by 550 mg 3x/day TID during week 2; dose reduction to 275 mg TID was allowed for intolerance or adverse events.

### DNA extraction

DNA was extracted using the ZymoBIOMICs 96 MagBead DNA kit. Fecal aliquots (either 1-2 punches with a Miltex biopsy punch for MICRO-PD samples or 1-2 mouse fecal pellets) were added to lysis tubes, and 750 µL lysis buffer was added. The lysis buffer and fecal samples were homogenized with 2 consecutive rounds of 5-minute bead beating (Mini-Beadbeater-96, BioSpec), with a 5-minute room-temperature waiting time between rounds. Samples were centrifuged at 15,000 rcf for 1 minute, then processed according to the manufacturer’s instructions and kit supplies for DNA purification.

### Metagenomics sequencing

The metagenomics sequencing libraries were prepared with the Illumina DNA Prep Tagmentation Kit according to the manufacturer’s instructions and sequenced on the NovaSeq 6000. Prior to sequencing, library quality was analyzed using both PicoGreen and Tapestation 4200 (Agilent, using D1000 DNA screentape and kit instructions). Reads were processed with FastP (0.20.1) for trimming, BMTagger (v3.101) for host read removal, MetaPhlAn 4 and HUMAnN 3.0 for taxonomic and functional profiling, and microbeCensus (v1.1.1) for normalization (*7–10*). Normalized taxa and gene abundances were subjected to PCA, PERMANOVA, and mixed-effects modeling using phyloseq (1.54.2), vegan (2.7.5), and nlme (3.1.169); gene set enrichment analysis was performed using the clusterProfiler package (4.18.4) (*11–13*).

### *Ex vivo* incubations

Pre-treatment baseline stool samples from the MICRO-PD study were stored at -80 ℃ until the time of study. Brain Heart Infusion broth (Fisher Scientific, BD241820) was supplemented with L-Cysteine hydrochloride (0.05% w/v), hemin (5 μg/ml), and vitamin K (1 μg/ml), termed BHI^CHV^, and was used as media for all cultures unless otherwise noted. In 1.5 mL microcentrifuge tubes, 100 mg of stool from each patient was thawed and vortexed for 1 min in 1 mL BHI^CHV^ containing glycerol (15% v/v) under anaerobic conditions. Samples were briefly centrifuged to settle debris. 500 µL supernatant (“fecal slurry”) was transferred to a new cryovial. Two μL fecal slurry was inoculated in triplicate into 180 μL of BHI^CHV^ media. The plates were non-TC-treated to prevent biofilm formation or bacterial clumping, which could interfere with uniform growth. The communities were grown at 37°C and shaken every 15 minutes, after which OD_600_ was read (Gen5 v3.08 software). At mid-exponential phase (7–8 hours), microbial communities were treated with rifaximin (RFX) to final concentrations of 0, 25, or 100 µg/mL. RFX treatment solutions were prepared in anaerobic BHI^CHV^ containing 5% (v/v) DMSO at concentrations of 0, 250, or 1,000 µg/mL RFX. For the 250 µg/mL treatment solution, 80 µL of a 5 mg/mL RFX stock in DMSO was combined with 1.52 mL BHI^CHV^. For the 1,000 µg/mL treatment solution, 32 µL of a 50 mg/mL RFX stock and 48 µL DMSO were combined with 1.52 mL BHI^CHV^. The vehicle treatment solution contained 80 µL DMSO and 1.52 mL BHI^CHV^. Twenty microliters of each treatment solution was added to 180 µL microbial cultures, yielding a final volume of 200 µL and final RFX concentrations of 0, 25, or 100 µg/mL, respectively. All conditions contained a final DMSO concentration of 0.5% (v/v).

### Targeted mass spectrometry of amino acids in *ex vivo* community supernatants

Metabolites from 30 µL frozen *ex vivo* supernatants (see *<u>Ex vivo</u>* <u>incubations</u> above) were extracted using 270 µL of 2:2:1 acetonitrile:methanol:water mixture containing a 1:111 dilution of cell-free amino acid standard (Sigma-Aldrich Cell Free Amino Acid Mixture ^13^C, ^15^N) chilled to -20 ℃. To extract, this mixture was vortexed and incubated on ice for 20 minutes, then centrifuged at 4℃ at maximum speed for 30 minutes. The clarified supernatant was transferred to a clean tube, and the solvent was evaporated using a SpeedVac with the heat turned off. Samples were resuspended in 150 µL of LC-MS grade water, and a 7-point serial dilution of amino acids was performed for quantitation. Samples were analyzed using a SCIEX ExionLC UPLC in series with SCIEX 7500 Triplequadrupole. 5 µl of each sample was injected and separated using Phenomenex’s Kinetex F5 2.6 mm, 2.1 x 150 mm (cat # 00F-4723-AN). The mobile phase scheme consists of A: H_2_O + 0.01% formic acid and B: acetonitrile + 0.01% formic acid. At a constant flow rate of 200 µl/min, metabolites were separated using the following gradient: 0.2 B% (initial), 0.2% B (2 min), 2% B (4 min), 64.8% B (8.5 min), 98% B (8.6 min), 98% B (11.5 min), 0.2% B (11.6 min), and 0.2% B (14 min). Data were acquired in positive mode with the following source parameters: GS1 = 60, GS2 = 70, CUR = 35, CAD = 9, TEM = 400, ISVF = 2200 (positive mode) and -2200 (negative mode). Data were generated using optimized MRM pairs determined from commercial standards. All MRM pairs used are described in **table S16**. Other parameters include EP: 10, CXP: 10, and Dwell Time: 3 ms. Peak areas were integrated using the built-in SCIEX OS software (version 2.1.6.59781).

### General mouse handling

All experimental protocols were approved by the UC San Francisco Institutional Animal Care and Use Committee. C57BL/6J mice (vendor #000664) were purchased from Jackson Laboratory (Bar Harbor, Maine) and housed in the UCSF Parnassus Services Building barrier facility. Mice for the 6-hydroxydopamine (6-OHDA) model were housed at the UCSF Sandler Neurosciences Center. Germ-free (GF) C57BL/6J mice were bred in-house in the UCSF Gnotobiotics Core facility. During rifaximin or vehicle treatment, GF mice were transferred from isolators to autoclaved Techniplast isocages with autoclaved bedding, food, water, and water bottles. Unless otherwise stated, all mice were aged 6-8 weeks at the start of antibiotic treatment. All mice were housed in groups of 2-5 per cage with a 12-hour light/12-hour dark cycle. CONV-R or GF C57BL/6J mice aged 6-8 weeks (n=6-17) were fed *ad libitum* with access to LabDiet 5058 (CONV-R) or LabDiet 5021 (GF) and sterilized water. All behavioral manipulations were performed during the light phase.

### Antibiotic treatment and rifaximin dose comparison between mice and PwPD

Rifaximin (RFX) was delivered in autoclaved drinking water at a concentration of 1.2 g/L in 0.5% hypromellose. Vehicle treatment was 0.5% hypromellose in autoclaved drinking water. Mouse dosage was selected based on prior literature with similar dosages (*14*). The broad-spectrum antibiotic cocktail AVNM was administered via autoclaved drinking water and consisted of ampicillin (1 g/L), vancomycin (0.5 g/L), neomycin (1 g/L), and metronidazole (0.5 g/L), sweetened with 1% w/v sucrose and filtered through a 0.22-µm filter. All antibiotic treatment was administered continuously for 2-4 weeks.

To compare RFX doses between mice and humans, we used the US Food and Drug Administration (FDA) guidelines of dose calculation based on animal body surface area (*15*). The first step of these recommendations involves converting doses to mg/kg. RFX in drinking water was given *ad libitum* to mice. In prior experiments with AVNM treatment, average per mouse daily water consumption was ∼5 mL per mouse per day. For the CONV-R mice in this study, the average weight was 0.0276 kg (**fig. S7B**). Therefore, the estimated daily dosage of RFX in mice was 217.4 mg/kg per mouse per day [(1.2 g rifaximin / 1 L water) * (1 L / 1000 mL) * ( 5 mL consumed per mouse per day) * (1000 mg / 1 g) * (1/0.0276 kg [weight of mouse]) = 217.4 mg/kg rifaximin consumed per mouse per day]. In the MICRO-PD clinical trial, patients took 275 mg of RFX 3x per day for the first week and 550 mg of RFX 3x per day for the second week. Based on the FDA dose conversion recommendations of assuming a 60 kg human weight and multiplying by 12.3 to get the mouse equivalent dosage, the PwPD in the MICRO-PD trial received a range of 169.1-338 mg/kg of RFX in mouse equivalent doses (Week 1 of MICRO-PD trial: 275 mg * 3 pills a day * (1/60 kg human) * 12.3 (conversion to get mouse-equivalent dose) = 169.1 mg/kg per day in mouse equivalent RFX dosage. Week 2 of MICRO-PD trial: 550 mg * 3 pills a day * (1/60 kg human) * 12.3 = 338 mg/kg per day in mouse equivalent RFX dosage). Therefore, the estimated mouse RFX daily dosage of 217.4 mg/kg is within the range of the mouse-equivalent RFX dosage of 69.1-338 mg/kg per day for the MICRO-PD clinical trial.

### Enumeration of live bacteria by colony-forming units (CFU)

Fresh fecal pellets were collected into pre-weighed sterile microcentrifuge tubes containing 1 mL BHI^CHAV^ (BHI^CHV^ + 1% v/v L-Arginine) broth. Tubes were weighed before and after sample collection to determine stool mass. Samples were homogenized by mechanically disrupting stool samples in BHI^CHAV^ using a pipette tip under biosafety cabinet conditions, and debris was allowed to settle. Serial 10-fold dilutions (10^-1^ to 10^-12^–10^-15^) were prepared in BHI^CHAV^. Aliquots (3 µL) from each dilution were plated anaerobically onto BHI^CHAV^ agar plates. Plates were incubated anaerobically on pre-reduced media at 37°C overnight. Colonies were counted the following day. Colony-forming units per milliliter were calculated as: colonies counted x 10^dilution factor * 1000 (µL/mL) / 3 µL plated. CFU per gram of fecal content was then calculated as: colony-forming units per milliliter plated per gram of fecal content plated.

### Quantitative PCR

Fecal samples were collected and weighed before DNA extraction. Genomic DNA was extracted using the Zymo ZymoBIOMICS 96 DNA Kit (Zymo Research) according to the manufacturer’s instructions, with final elution in 50 µL nuclease-free water (see **DNA extraction** above for more details). Quantitative PCR (qPCR) was performed using SYBR Green chemistry (SYBR Select CFX Master Mix, Bio-Rad) on a CFX96 Thermocycler (Bio-Rad). Each reaction contained 1 µL nuclease-free water, 2 µL of a 20 µM forward/reverse primer mix targeting *E. faecalis* 16S rRNA (Forward: CGCTTCTTTCCTCCCGAGT; Reverse: GCCATGCGGCATAAACTG **table S5**) or 16SrRNA universal primers (Forward: CGTCGGCAGCGTCAGATGTGTATAAGAGACAGGTGYCAGCMGCCGCGGTAA; Reverse: GTCTCGTGGGCTCGGAGATGTGTATAAGAGACAGGGACTACNVGGGTWTCTAAT table S5), 5 µL SYBR Select Master Mix, and 2 µL template DNA (10 µL total reaction volume). Samples were run in technical triplicate. Water was included as a no-template control, and *E. faecalis* DNA or DNA from a CONV-R mouse stool sample was used as a positive control. Cycling conditions were as follows: initial denaturation at 95°C for 5 minutes, followed by 34 cycles of 95°C for 1 minute, 60°C for 1 minute, and 72°C for 1 minute, with a final extension at 34°C for 5 minutes. Cq values were averaged across 3 technical replicates, and outliers were excluded when the replicate deviated more than 0.5 Cq. Log_10_ copy number per reaction was calculated using a standard curve derived from serial dilutions of wild-type *E. faecalis*: log_10_(CFU per reaction) = (Cq-35.6)/-2.001 as determined from the linear portion of the standard curve (R² = 0.9363). To calculate log_10_ *E. faecalis* copy number per gram of fecal content, values were adjusted for extraction volume and input material. Given a 50 µL elution volume and 2 µL template per reaction, the weight normalization factor was: 25 * (1/sample weight in grams). Thus, the final abundance was calculated as: log_10_(*E. faecalis* copies per gram) = (Cq-35.6)/(−2.001)+ log_10_(25 / sample weight in grams).

### 16S rRNA sequencing

For 16S rRNA gene sequencing, the V4 region was amplified using primers targeting the 515F/806R regions (**table S5**), followed by amplicon indexing and sequencing on an Illumina MiSeq. Specifically, 1 µL of extracted DNA was added to a reaction mix containing 0.45 µL DMSO, 0.0045 SYBR Green I 10x diluted in DMSO to 1000x, KAPA HiFi PCR kit (1.8 µL 5X KAPA HiFi Buffer, 0.27 µL 10 mM dNTPs, 0.181 µL KAPA HiFi polymerase), 0.045 µL of each amplification primer (final concentration 1µM), and 6.2055 µL nuclease-free water. A BioRad CFX real-time PCR machine amplified four 10-fold dilutions of each DNA extraction with the following running conditions: 5 min 95°C, 20x (20 sec 98°C, 15 sec 55°C, 60 sec 72°C), hold 4°C. For the indexing PCR, the dilution that did not plateau was selected. 10 µL of 100-fold diluted primary PCR reaction in nuclease-free water, and the following components were used from the KAPA HiFi PCR kit: 4 µL 5X KAPA HiFi buffer, 0.6 µL 10 mM dNTPs, 1µL DMSO, 0.4 µL KAPA HiFi polymerase, and 4 µL indexing primer. Indexing PCR was performed in a BioRad C1000 Touch Thermal Cycler with the following parameters in 96-well PCR plates: 5 min 95°C, 20x (20 sec 98°C, 15 sec 55°C, 60 sec 72°C), hold 4°C. Amplicon concentration was quantified with the Invitrogen quant-iT PicoGreen DNA assay kit using the manufacturer’s instructions, equimolar pooled, and gel purified using the manufacturer’s instructions for the Qiagen QIAquick Gel Extraction Kit. Libraries were spiked with 15% PhiX and sequenced on either an Illumina MiSeq V3 or MiSeq i100 instrument. Reads were processed in QIIME2 (v2025.7), using cutadapt to remove primers, followed by DADA2-based quality filtering, denoising, paired-end read merging, chimera removal, and amplicon sequence variant (ASV) generation. ASVs were filtered to the expected V4 amplicon length (250-255 bp), and taxonomy was assigned using a naïve Bayes classifier trained on the SILVA v138 database specific to the 515F/806R V4 region (*16–19*). ASVs or genera were included in analyses when they occurred in at minimum 10% of samples. Normalized taxa and gene abundances were subjected to PCA, PERMANOVA, and mixed-effects modeling using phyloseq (1.54.2), vegan (2.7.5), and nlme (3.1.169); gene set enrichment analysis was performed using the clusterProfiler package (4.18.4) (*11–13*).

### 6-hydroxydopamine (6-OHDA) unilateral lesion model

The unilateral 6-OHDA lesion of the medial forebrain bundle (MFB) was performed as in the Nelson lab standard protocol (*1*, *2*). Adult (6-8-week-old) C57BL/6J mixed sex mice were anesthetized with an injection of ketamine/xylazine, followed by maintenance with 0.5-1.0% inhaled isoflurane and placed in a stereotaxic frame. 6-OHDA hydrobromide (5 µg dissolved fresh in 0.02% ascorbic acid in saline) was injected into the left medial forebrain bundle using the Nelson lab’s validated stereotaxic coordinates and volumes (1.0 AP, +1.0 ML, 4.9 mm DV in the left MFB with 1-1.5 µL 6-OHDA-bromide injected with a 33-gauge needle). After surgery, mice recovered on a warmed pad and received postoperative analgesia in accordance with UC San Francisco veterinary guidelines. Three weeks after lesioning, lesion efficacy was confirmed behaviorally (contralateral rotational bias and reduced spontaneous locomotion). Post-operatively, 6-OHDA mice were given either rifaximin or vehicle in autoclaved drinking water for four weeks (see *<u>Antibiotic treatment</u>* section above).

### Behavioral analyses in the 6-OHDA mouse model

After 1 month of antibiotic treatment, mice began behavioral testing. All mice were habituated to the open field (25-cm-diameter clear acrylic containers) for 10 minutes prior to collecting data. Mice were monitored with two cameras: one directly above the mice to capture overall locomotion and one in front of the chamber to capture fine motor movements. Spontaneous locomotion was recorded in 20-minute sessions, and movement was captured using video-tracking systems (e.g., Noldus EthoVision) under standard overhead lighting. Rotational behavior (ipsilateral/contralateral turns) was quantified using video-tracking software. In L-dopa sessions, mice were given 10 mg/kg L-dopa and 5 mg/kg benserazide, dissolved in water, via oral gavage prior to behavioral scoring. Dyskinesia was scored by trained, blinded raters using the validated scale for the unilateral 6-OHDA model (*20*). AIMs were evaluated every 20 minutes following L-dopa dosing (0–120 minutes post-dose) and summarized as total AIMs and AIM subscores (axial, limb, and orolingual). Scoring was performed in a clean, clear cage for visualization.

### L-dopa pharmacokinetics (PK)

Mice were acclimated to the laboratory environment for at least 30 minutes prior to the start of oral gavage with L-dopa and carbidopa. Staggered gavages began at 9:00 am, unless mice were fasted beforehand, after at least 30 min of laboratory acclimation, with 5 minutes between each mouse. For fasting experiments, mice were transferred to a fresh cage without food but with autoclaved water for 4 hours before oral gavage at 11:00 am. Via oral gavage with autoclaved 20-gauge gavage needles, mice were administered 10 mg/kg d3-phenyl-L-dopa and 3 mg/kg carbidopa in (0.25% carboxymethylcellulose). Whole blood (∼20-30 µL per timepoint) was collected from the tail vein into heparinized tubes at 0, 0.25, 0.5, 1.0, 1.5, and 3.0 hours post-dose. Blood was kept on ice, and whole blood aliquots were snap-frozen on dry ice and stored at -80°C until analysis. For PK-derived measures, concentration-time curves were constructed, and AUC0–180 was calculated using Prism v11.0.1 via trapezoidal integration; T_max_ and C_max_ were obtained directly from the data (i.e., T_max_ was defined as the time of maximal concentration, and C_max_ was the maximal concentration).

### Extraction and analysis of L-dopa from murine tail vein blood

Quantification was performed in collaboration with the UCSF Quantitative Metabolite Analysis Center (QMAC). To extract metabolites, 5 µL whole blood was transferred to a fresh tube and mixed with 270 µL chilled methanol (MeOH). Samples were briefly vortexed and incubated on ice for 20 minutes. Samples were then dried via SpeedVac and resuspended in 300 μL UltraPure water. After centrifugation (21,130 rcf, 30 min, 4°C), 150 µL of the extraction mixture was loaded into mass spectrometry vials. Samples were loaded into a SCIEX Triple Quad 7500 instrument for LC-MS/MS. The autosampler was maintained at 4°C. A 5 μl sample was injected into a Kinetex 2.6 µm F5 100 Å LC Column (100 x 2.1 mm) at 35°C. The mobile phase was HPLC-grade water + 0.1% formic acid (A) and acetonitrile + 0.1% formic acid (B). A flow rate of 0.4 ml/min was used for the following gradient elution profile: 0% B at 0-2 min, gradient to 100% B from 2 to 5.9 min, gradient to 0% (B) at 5.9-6 min. Chromatographic separation was performed using the same column and mobile phase scheme as the amino acid panel with the following gradient: 0% B (initial), 0% B (6 min), 98% B (6.1 min), 98% B (8 min), 0% B (8.1 min), and 0% B (12 min) at a constant flow rate of 200 µl/min. Mass spectrometric detection was performed using electrospray ionization in multiple reaction monitoring (MRM) mode in positive-ion mode. Ion source parameters were as follows: curtain gas, 32 psi; ion source gas 1, 45 psi; ion source gas 2, 60 psi; source temperature, 350°C; and ion-spray voltage, 2000 V. Q1 and Q3 were operated at unit resolution with a CAD gas setting of 9. The pause and settling times were 5.007 and 15 ms, respectively. Analytes were detected using an optimized MRM pair from commercially bought standards. All MRM pairs used are described in **table S17**. Peak areas were integrated using the built-in SCIEX OS software (version 2.1.6.59781).

### Intestinal and liver bulk RNA sequencing

At designated endpoints, mice were euthanized by CO₂ asphyxiation or pentobarbital overdose followed by cervical dislocation per IACUC guidance. Segments of the small intestine (duodenum, jejunum, ileum), cecum, colon, liver, kidney, and brain were rapidly harvested and flash-frozen in liquid nitrogen. Intestinal segments were collected from the duodenum, jejunum, and ileum in 1 cm segments for RNA extraction, immediately snap-frozen in liquid nitrogen, and stored at −80°C. Total RNA was isolated from intestinal and liver tissue by first pulverizing the flash-frozen tissue using a mortar and pestle, treating the pestle with ThermoFisher RNase Away spray and liquid nitrogen in the bowl to keep the tissue frozen. To the pulverized powder, Qiagen RLT buffer and 14.3 M β-mercaptoethanol (BME) were added in RNAse-free microcentrifuge tubes (10 µL BME per 1 mL RLT buffer). Tissue homogenization was achieved by passing the mixture of pulverized tissue, RLT buffer, and BME through a 21-gauge needle 10 times, then centrifuging at maximum speed at 4 ℃ for 3 minutes, and then following the manufacturer’s instructions for the RNeasy Mini kit (Qiagen) with on-column DNase treatment. RNA integrity was assessed with an Agilent TapeStation using the Agilent RNA ScreenTape manufacturer’s instructions (RIN ≥7 accepted for library prep). Libraries were prepared using the NEBNext Ultra II Directional RNA Library Prep Kit with poly(A) selection, and sequenced on an Illumina NovaSeq 6000 platform to produce 2×150 bp paired-end reads. Raw fastq files were quality-checked and trimmed (fastq-mcf) (*21*). Reads were aligned to the mouse reference genome using Bowtie2 (*22*, *23*). Gene counts were generated with HTSeq (*24*). Downstream differential expression was conducted in R using the DESeq2 pipeline (*25*). Transcripts with |log2 fold change|≥1 and Benjamini–Hochberg adjusted *p*-value (p_adj_) < 0.1 were considered differentially expressed. Principal components analysis (PCA) and other visualizations were generated in R.

### Conventionalization of gnotobiotic mice

For colonization with a mouse microbiome, stool from CONV-R mice was diluted to 1:10 (g/mL) in reduced PBS in an anaerobic chamber and homogenized using pre-equilibrated reagents and supplies. Insoluble material was separated from supernatant by centrifugation at 50 x rcf for 1 minute. Aliquots of supernatant (100 µl per mouse) were gavaged into germ-free mice. Mice were conventionalized for 1 week in Techniplast cages prior to rifaximin treatment.

### Untargeted metabolomics from murine blood

Untargeted high-resolution mass spectrometry analysis was performed using a Sciex Exion UPLC coupled to a Sciex TripleTOF 6600+ mass spectrometer. A 5 µL aliquot was analyzed using a Kinetex F5 2.6 mm 100 Å, 2.1 x 150 mm column (Phenomenex, cat # 00f-4723-AN) with the following mobile phase scheme: water with 0.1% formic acid (mobile phase A) and ACN with 0.1% formic acid (mobile phase B). With a constant flow rate of 200 µL/min, the 20-minute gradient program consisted of: 0.2% B (initial), 0.2% B (2 min), 98% B (14 min), 98% B (16 min), 0.2% B (16.1 min), and 0.2% B (20 min). Data were acquired in both positive (ISVF = 5500) and negative (ISVF = -4500) ionization modes separately using data-dependent data acquisition (DDA). Data were collected across an m/z range of 50-1000 with the top 20 most abundant ions selected for MS/MS with a total cycle time of 0.650 s. Other experimental parameters include a collision energy of 35V with a spread of 15V, DP = 40, EP, =10, CXP = 15, GS1 = 60, GS2 = 80, CUR = 35, IRD = 66, IRW = 24, and TEM = 400° C. Data Processing was conducted using MS-DIAL (version 4).

### Stool metabolite extraction and targeted mass spectrometry

Stool samples from MICRO-PD participants collected at the baseline timepoint and mouse stool samples were analyzed for amino acid content. Samples were stored at -80°C prior to processing. Frozen stool samples were lyophilized using a laboratory lyophilizer operated at -50°C and <80– 100 mTorr. Following lyophilization, 10±2 mg of dried fecal material (minimum 10 mg, maximum 15 mg) was weighed into Precellys homogenization tubes containing zirconium beads. Metabolites were extracted using a solvent mixture of acetonitrile:methanol:water (2:2:1, v/v/v). The extraction buffer was prepared fresh by combining acetonitrile (ACN), MeOH, and LC–MS grade water in a 2:2:1 ratio. Approximately 10% excess extraction solvent was prepared to account for handling losses and to prepare standard curves. The extraction buffer was supplemented with an internal standard, diluted 20-fold relative to the concentration used in previous experiments, following consultation with the metabolomics core facility. A total of 4 µL of internal standard solution was added per 1 mL of extraction buffer. Extraction solvent was added to each sample at a ratio of 500 µL per 7.5 mg of dry fecal weight, with the exact volume adjusted to the sample mass. Samples were homogenized using a Precellys 24 homogenizer pre-cooled with dry ice (6400 rpm, 3 cycles of 20 s with 30 s rest between cycles using the “hard” setting). Following homogenization, samples were incubated on ice for 30 minutes to facilitate extraction. Samples were then centrifuged at 12,000 rpm for 10 minutes to pellet insoluble debris. A total of 270 µL of supernatant was transferred to labeled microcentrifuge tubes and dried to completion in a speed vacuum concentrator without heat. Dried extracts were resuspended in 108 µL of LC–MS grade water and mixed thoroughly by vortexing or pipetting. Samples were filtered using 0.2 µm filters prior to analysis and transferred to HPLC vials with inserts or filtered using plate-based filtration followed by centrifugation at 3200 rpm. Final analytical samples were diluted 60-fold prior to injection. Prepared samples were stored at 4°C or below until analysis. Liquid chromatography was executed using a Shimadzu Nexera X2 UHPLC system equipped with Phenomenex’s Kinetex® F5 column (2.6 µm, 100 Å, 150 × 2.1 mm, cat # 00F-4723-AN). Mobile phase A consisted of water with 0.1% formic acid, and mobile phase B consisted of acetonitrile with 0.1% formic acid. Chromatographic separation was performed at a constant flow rate of 200 µL/min. Mobile phase B was held at 0.2% until 2.0 min, increased to 2% at 4.0 min, and to 64.8% at 8.5 min, followed by an increase to 98% B at 8.6 min. The column was held at 98% B until 11.0 min, returned to 0.2% B at 11.1 min, and re-equilibrated at 0.2% B until 14.0 min. Mass spectrometric detection was performed using a SCIEX QQQ (Triple Quad) 7500 mass spectrometer in both positive and negative-ion modes using multiple reaction monitoring (MRM). The ion source parameters were as follows: curtain gas, 35 psi; ion source gas 1, 60 psi; ion source gas 2, 70 psi; source temperature, 400°C; and ion-spray voltage, 2200 V. Q1 and Q3 were operated at unit resolution, with a CAD gas setting of 9. The pause and settling times were 5.007 and 15 ms, respectively. Amino acids were quantified using calibration curves constructed from the peak-area ratio of each analyte to its corresponding isotopically labeled internal standard. Analyte-specific precursor/product ion transitions and compound-dependent MRM parameters are provided in **table S16**. Seven-point standard curves were prepared using authentic amino acid standards, each containing a constant concentration of a corresponding isotopically labeled internal standard, with a maximum analyte amount of 5 ng injected, followed by serial dilutions spanning ∼2,000–10,000-fold.

### Statistical analysis

Statistical analyses were performed in R (v4.5.2) or GraphPad Prism (v11.0.1), and data visualizations were generated using ggplot2 or GraphPad Prism (*26*). The statistical test used for each analysis, sample size, definition of the experimental unit, and multiple-comparison procedure, where applicable, are specified in the corresponding figure legend. Unless otherwise indicated, statistical tests were two-sided. Statistical significance was defined as *p* < 0.05 for individual hypothesis tests. For high-dimensional analyses in which multiple features were tested, *p*-values were adjusted for multiple comparisons using the Benjamini-Hochberg false discovery rate (FDR) procedure, with the FDR threshold specified for each analysis. Biological replicates, rather than technical replicates, were treated as independent observations unless otherwise indicated.

For microbiome analyses, relative abundance data were treated as compositional. Taxonomic and functional abundance data were center-log ratio (CLR)-transformed, where indicated, before calculating Euclidean (Aitchison) distances and downstream statistical modeling. Differences in microbial community composition between experimental groups were assessed by permutational multivariate analysis of variance (PERMANOVA) (*27*). For longitudinal human microbiome analyses, within-participant changes from baseline were calculated before comparisons between the RFX and placebo groups where indicated. Changes in species richness and Aitchison distance to baseline between treatment groups were evaluated using two-sided Wilcoxon rank-sum tests. Differential taxonomic abundance was assessed using linear models of CLR-transformed abundance, with patient stratification incorporated for longitudinal human analyses. Multiple testing across taxa was controlled using the Benjamini-Hochberg procedure, with FDR < 0.2 used to identify RFX-associated genera. Associations between continuous microbiome variables were evaluated using Spearman’s rank correlation, where indicated.

For mouse experiments comparing two independent groups, continuous outcomes were analyzed using two-sided Wilcoxon rank-sum tests or two-sided Student’s/Welch’s *t*-tests as specified in the figure legends. Experiments containing multiple treatment groups and/or repeated experimental conditions were analyzed using 2-way analysis of variance (ANOVA), followed by Sidak’s or Tukey’s multiple-comparison correction as indicated. Behavioral outcomes in the 6-OHDA model were analyzed across treatment and experimental time using 2-way ANOVA with Sidak’s multiple-comparison correction. Behavioral experiments were conducted across three independent mouse cohorts, with individual mice representing biological replicates.

For pharmacokinetic experiments, L-dopa concentration-time profiles were analyzed across treatment and sampling time using 2-way ANOVA with Sidak’s multiple-comparison correction. Area under the concentration-time curve from 0 to 180 min (AUC₀–₁₈₀) was calculated by trapezoidal integration. Maximum observed concentration (Cmax) and time to maximum observed concentration (Tmax) were obtained directly from the concentration-time data. Between-treatment comparisons of PK-derived parameters were performed using the tests specified in the corresponding figure legends. The effects of RFX were evaluated separately in CONV-R and GF animals.

For RNA-sequencing analyses, differential expression was performed using the DESeq2 pipeline. Genes with an absolute log2 fold change ≥1 and Benjamini-Hochberg-adjusted *p* < 0.1 were considered differentially expressed. Gene Ontology Biological Process enrichment was performed separately for genes increased and decreased by RFX within each tissue and colonization condition, with enrichment *p*-values corrected using the Benjamini-Hochberg procedure. Candidate L-dopa transporter and metabolism genes were compared between vehicle- and RFX-treated animals within each colonization condition using two-sided Wilcoxon rank-sum tests.

For metabolomics analyses, data acquisition and peak integration were performed using SCIEX OS software (version 2.1.6.59781). Individual metabolite abundances were compared between treatment groups using two-tailed Welch’s *t*-tests or Wilcoxon rank-sum tests as indicated in the corresponding figure legends. Amino acid concentrations from targeted metabolomics were similarly compared between experimental groups using nonparametric Wilcoxon rank-sum tests, where indicated.

For longitudinal clinical analyses relating microbial functional capacity to L-dopa response, changes in CLR-transformed KEGG ortholog (KO) abundance were modeled as a function of change in OFF time, adjusting for age and sex and including patient as a random effect to account for repeated measurements. KOs passing the threshold of *p* < 0.05 were considered associated with a change in OFF time. Enrichment of amino-acid biosynthesis KOs among KOs associated with increased versus decreased OFF time was evaluated using Fisher’s exact test. For baseline stool metabolomics analyses, participants were stratified by whether individual amino acid concentrations were above or below the cohort median, and L-dopa daily dose was compared between groups using two-sided Wilcoxon rank-sum tests. Associations between high versus low stool amino-acid concentrations and microbial KO abundance were evaluated using Wilcoxon rank-sum tests with Benjamini-Hochberg correction.

### Supplementary Figures and Figure Legends

**Fig. S1.**
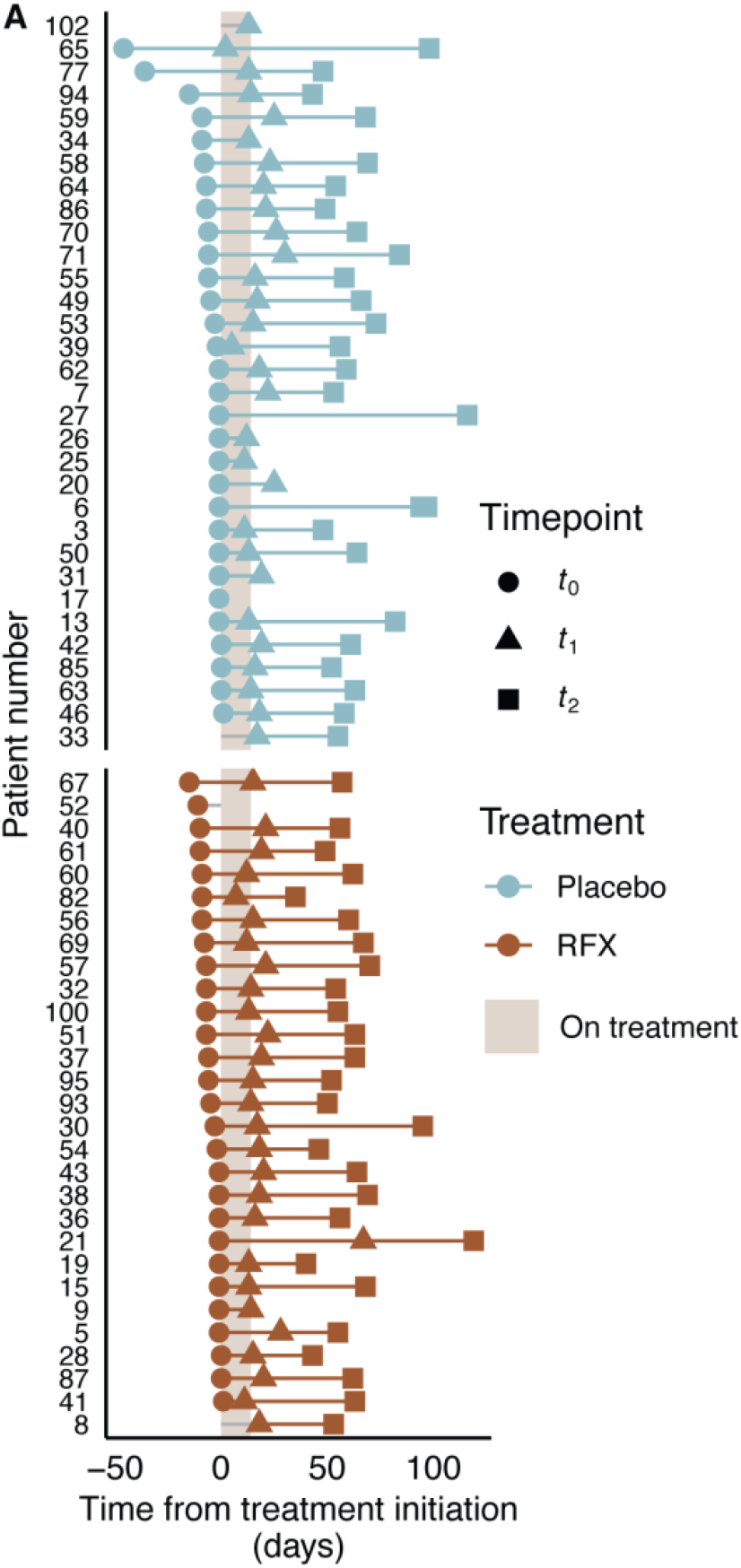
Precise timing of MICRO-PD patient sample collection. Day zero was set to the initiation of rifaximin (RFX; dark orange) or placebo (light blue) administration. Each line represents an individual patient sampled at baseline (circles), post-treatment initiation (triangles), or washout (squares). Beige shading indicates the 2-week treatment period.

**Fig. S2.**
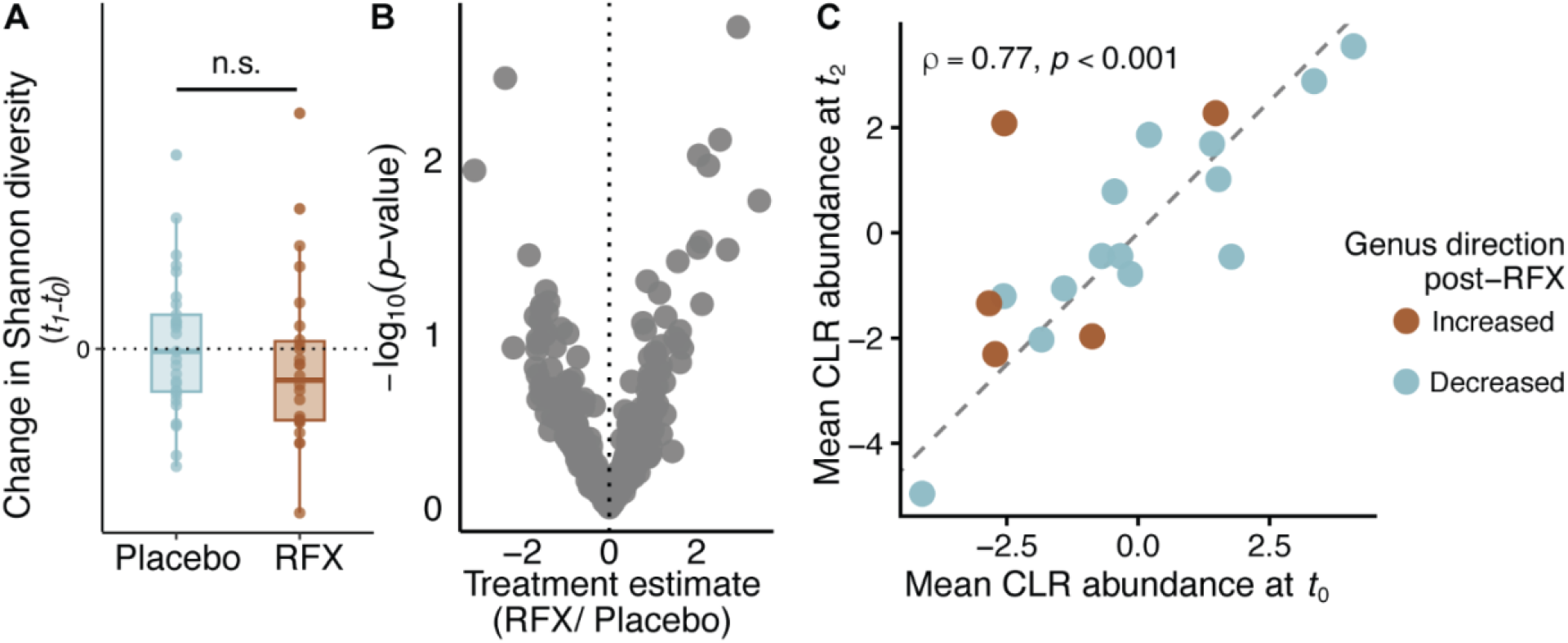
Post-rifaximin changes in microbial genera revert after treatment cessation. **(A)** Change in Shannon diversity for patients treated with rifaximin (RFX) at post-treatment (*t_1_*) relative to pre-treatment (*t_0_*), calculated using sequence genome bins (SGBs). **(B)** Identification of non-significant genera (grey dots) when comparing RFX treatment to placebo treatment at the treatment cessation timepoint (*t_2_*) relative to pre-treatment (*t_0_*) using a patient-stratified linear model of center log ratio (CLR) transformed and normalized genera abundance in treatment cessation and baseline timepoints (FDR for all genera > 0.2). **(C)** Correlation of genera that were significantly altered after RFX treatment at pre-treatment (*t_0_*) and after treatment cessation (*t_2_*). The dotted line has a slope of 1 and an intercept of 0. Lines are medians; points are individual samples (A) or genera (B, C). Statistics: n.s. = *p*>0.05, \**p*<0.05, (A) Wilcoxon rank-sum test; (B) Linear model for genus-level abundance ∼ treatment (FDR>0.2); (C) Spearman correlation. *n*=63 Parkinson’s disease patients.

**Fig. S3.**
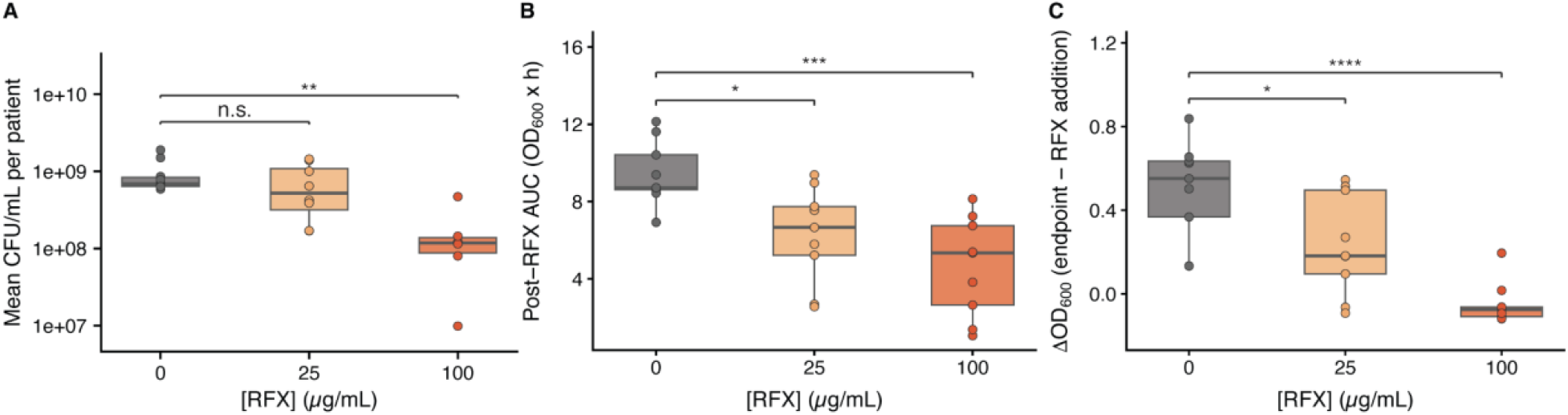
Rifaximin inhibits growth of *ex vivo* communities from Parkinson’s patients. **(A)** Mean (of three technical replicates per patient) colony-forming units (CFU/mL) for *ex vivo* samples after variable RFX concentrations (0, 25, or 100 µg/mL) were added during mid-exponential phase. Plating for colony-forming unit calculations occurred at the end of the growth curve. **(B)** Area under the curve (AUC) of OD_600_ for growth curves from the point of RFX addition to the end of the growth curve. **(C)** Change in OD_600_ for growth curves from the end point to the point of RFX addition. Lines are medians; points are the mean of individual samples tested in triplicate (A, B, C). Statistics: n.s.= *p*>0.05, \**p*<0.05, \*\**p*<0.01, \*\*\**p*<0.001, \*\*\**p*<0.0001 (A, B, C) Wilcoxon rank-sum test.

**Fig. S4.**
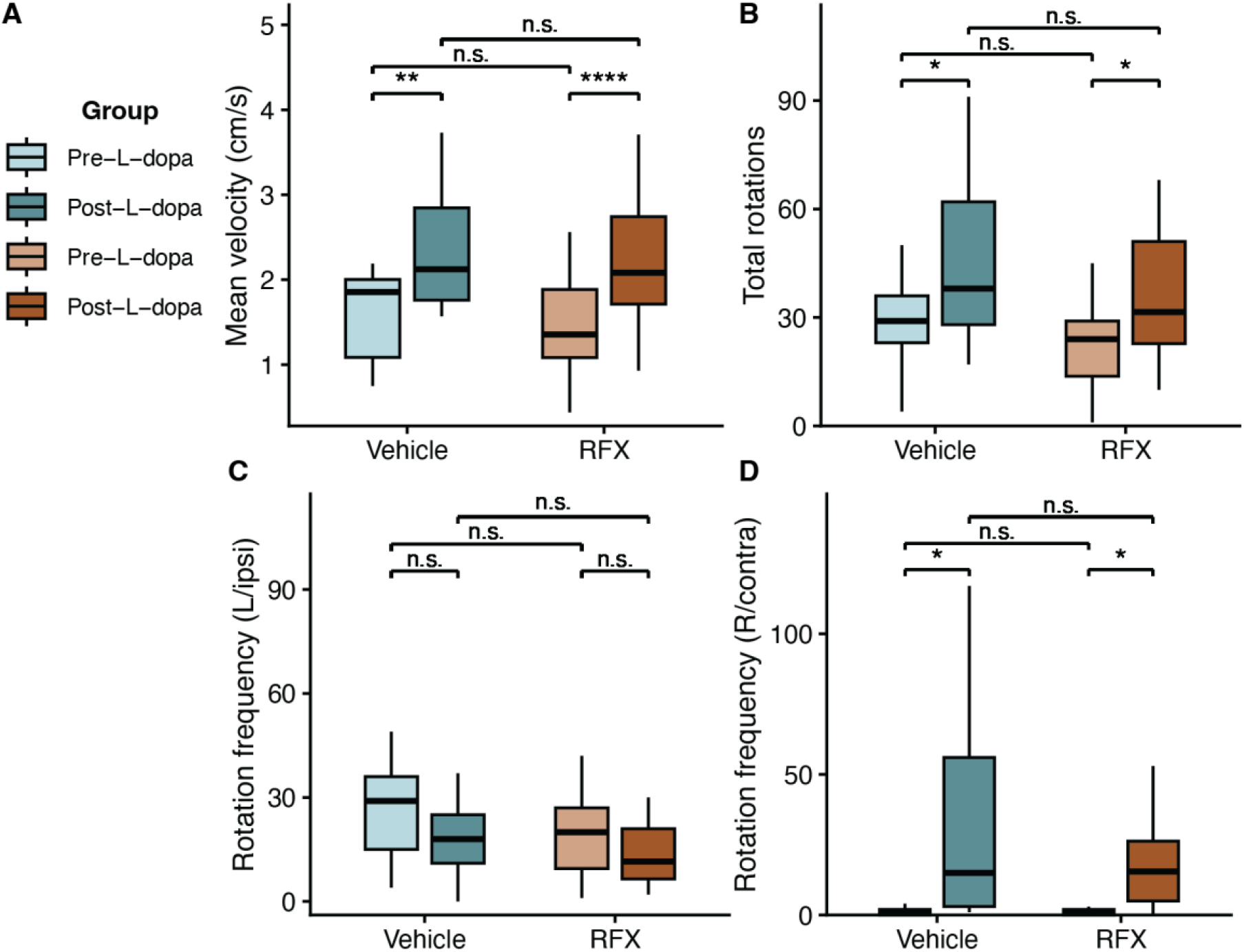
Rifaximin does not differentially impact L-dopa-induced movement behavior. After induction of the 6-hydroxydopamine (6-OHDA) model, mice were treated with vehicle (0.5% hypromellose in autoclaved water), rifaximin (RFX, 1.2 g/L in 0.5% hypromellose in autoclaved water) for 1 month, followed by weekly L-dopa and benserazide oral gavage (10/5 mg/kg, respectively) and behavioral evaluation. **(A)** For the 6-OHDA model, mean velocity (cm/s) was measured in the open field task before and after L-dopa treatment, and after a month of either RFX or vehicle treatment, for all mice. **(B)** Total rotations before and after L-dopa. **(C)** Rotational frequency on the left (L) or ipsilateral side to the 6-OHDA injection before and after L-dopa. **(D)** Rotational frequency toward the right (R) or contralateral side to the 6-OHDA injection before and after L-dopa. Data are presented as box plots showing the median (center line), interquartile range (box bounds), and 1.5× the interquartile range (whiskers) (A-D). Statistics: n.s. = *p*>0.05, \**p*<0.05, \*\**p*<0.01, \*\*\*\**p*<0.0001, 2-way mixed ANOVA with Treatment (Vehicle vs. RFX) as the between-subjects factor and Timepoint (Pre- vs. Post-L-dopa) as the within-subjects factor. Post hoc pairwise comparisons were performed using two-tailed Wilcoxon signed-rank tests for paired within-subject comparisons (Pre- vs. Post-L-dopa) and two-tailed Mann–Whitney U tests for unpaired between-group comparisons (Vehicle vs. RFX).

**Fig. S5.**
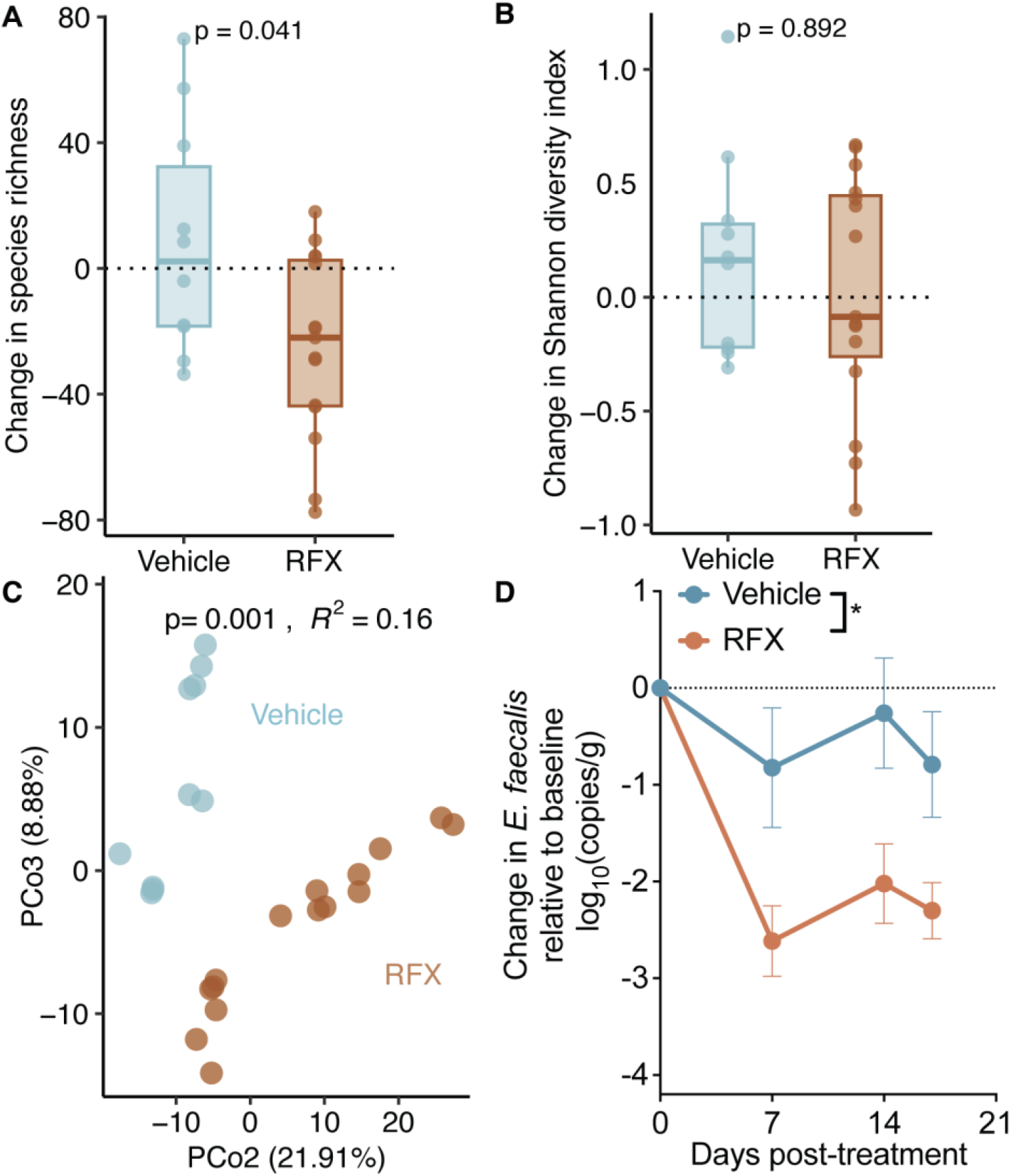
Rifaximin alters the gut microbiota in the 6-hydroxydopamine model of Parkinson’s disease. **(A)** Change in species richness relative to pre-treatment for 35 days post-vehicle or rifaximin (RFX, 1.2 g/L) treatment in the 6-hydroxydopamine (6-OHDA) model. **(B)** Change in Shannon diversity index for vehicle or RFX-treated mice 35 days post-treatment in the 6-OHDA model. **(C)** Principal coordinates analysis (CLR-Euclidean distance metric on ASV-level data) for 6-OHDA mice treated with RFX or vehicle after 35 days of treatment. **(D)** Change in *E. faecalis* as measured by quantitative PCR from baseline over the course of 17 days of treatment with either vehicle or RFX in the 6-OHDA model. (A-D). Statistics: n.s. = *p*>0.05, \**p*<0.05, \*\**p*<0.01 (*n*=6-13 mice/group). (A,B) Wilcoxon rank-sum test, (C) PERMANOVA, (D) 2-way ANOVA with Sidak’s correction.

**Fig. S6.**
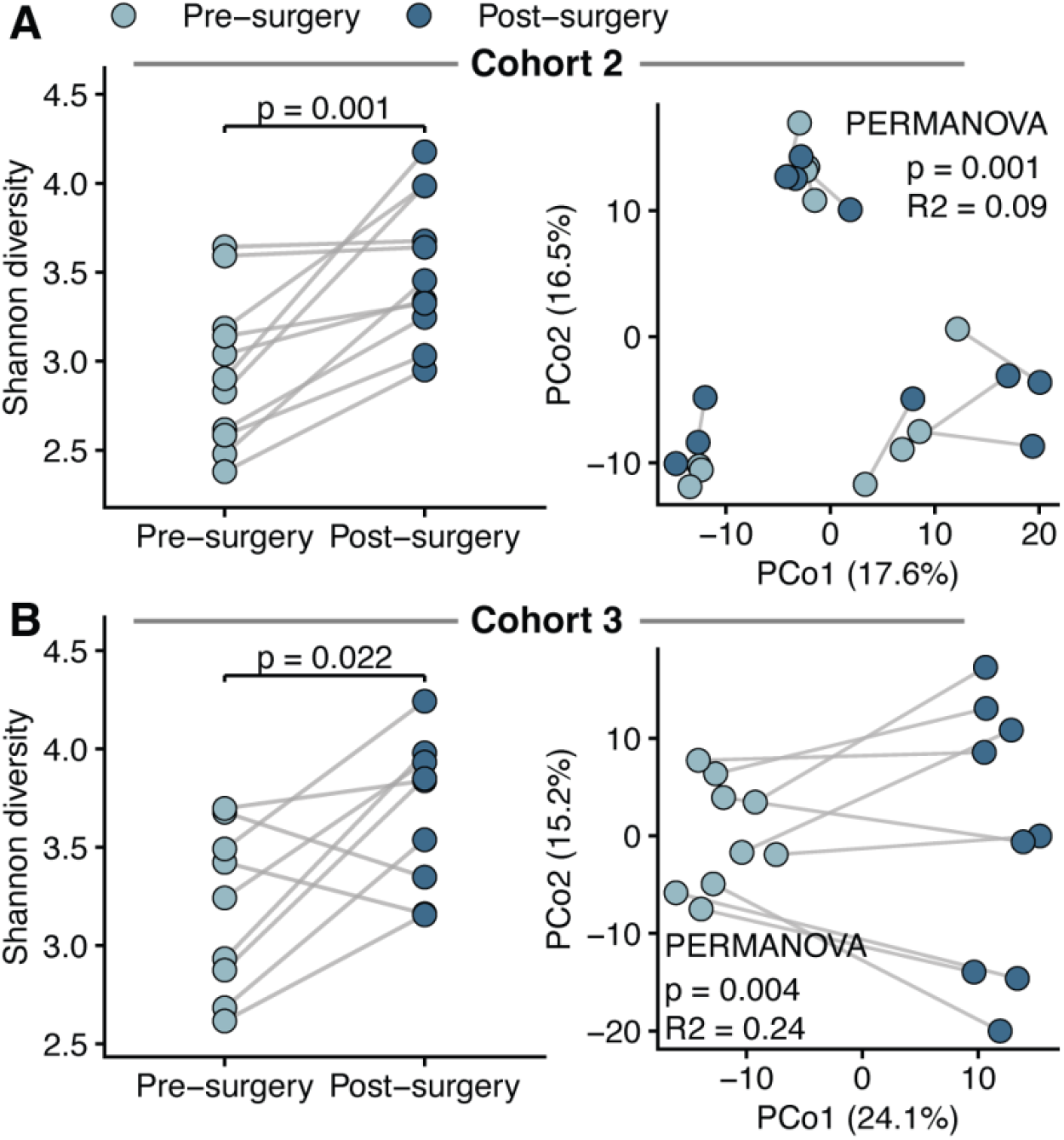
The microbiome of mice after 6-OHDA injection differs from baseline. **(A)** Left side: The Shannon diversity metric, calculated based on amplicon sequence variant (ASV) abundances either before or after 6-hydroxydopamine (6-OHDA) injection (pre- or post-surgery) for cohort 2. Right side: Principal components analysis (CLR-Euclidean distance metric on ASV-level data) for cohort 2. **(B)** Left side: Shannon diversity metric, calculated on ASV-level abundances pre- or post-6-OHDA injection for cohort 3. Right side: Principal component analysis (CLR-Euclidean distance metric on ASV-level data) for cohort 3. Dots are individual points, connecting lines denote samples from the same animal. Statistics: *n*=8-12 mice/group across 2 cohorts (Cohort 1 did not include sampling before and after 6-OHDA injection). (A,B, left side) Linear mixed-effects model: Shannon ∼ Surgery state; random intercept = Mouse ID, (A,B, right side) PERMANOVA for surgery state stratified by Mouse ID.

**Fig. S7.**
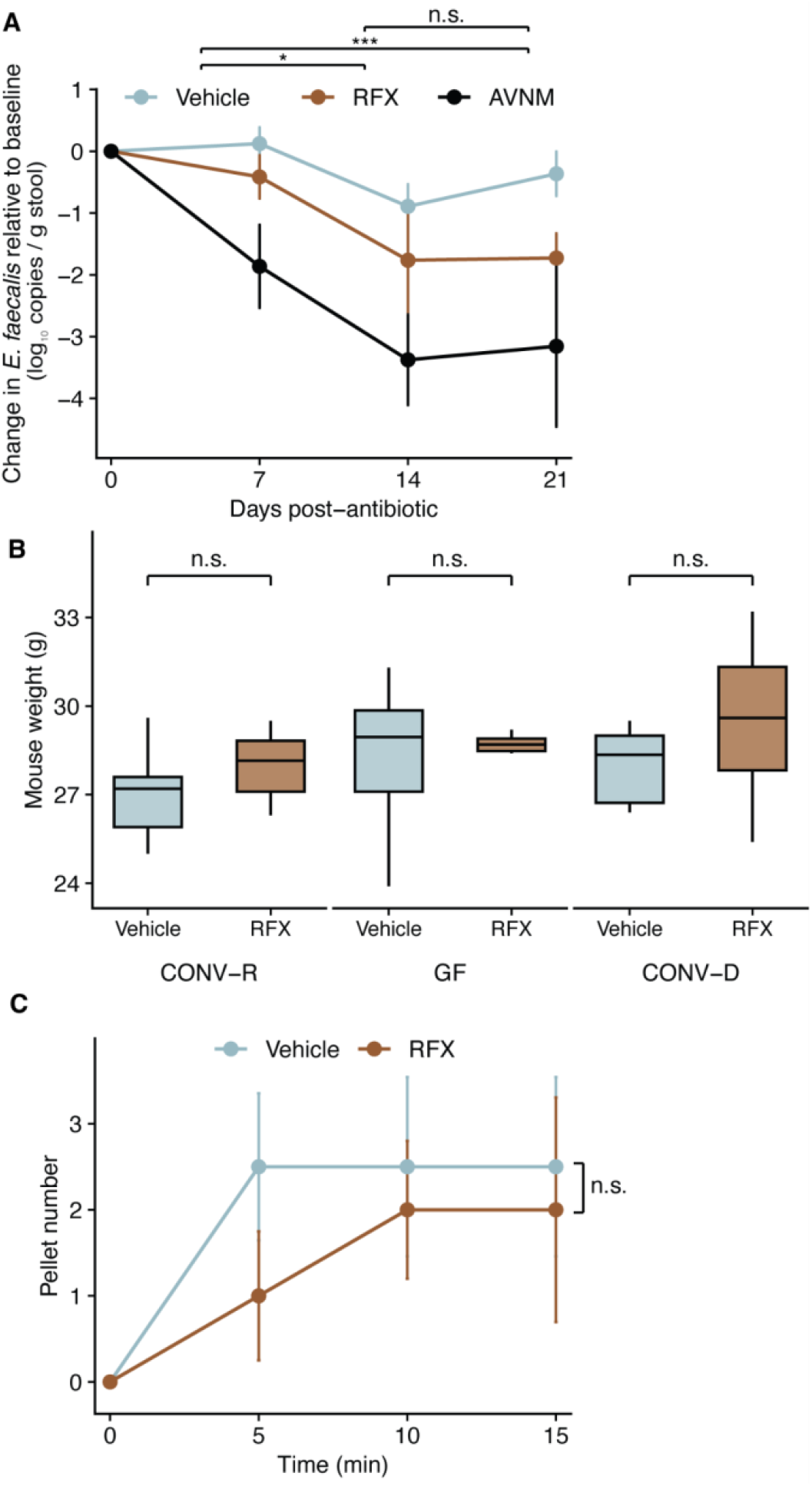
Rifaximin reduces *E. faecalis* but does not impact mouse fecal pellet production or body weight. **(A)** Change in *E. faecalis* as measured by quantitative PCR from baseline over the course of three weeks of treatment with either vehicle, rifaximin (RFX), or broad-spectrum antibiotics (AVNM=ampicillin, vancomycin, neomycin, and metronidazole) for CONV-R mice. **(B)** Body weight at sacrifice for RFX and vehicle-treated mice from the following colonization groups: CONV-R, germ-free (GF), or conventionalized (CONV-D). **(C)** Fecal pellets produced by either vehicle or RFX-treated CONV-R mice over the course of 15 minutes. (A,C) Dots and connecting lines represent means; error bars represent the standard error of the mean. (B) Lines are medians. Statistics: n.s. = *p*>0.05, \**p*<0.05, \*\*\**p*<0.001. (A,C) 2-way ANOVA with Tukey’s correction, (B) Wilcoxon rank-sum test. *n*=5-6 mice/group.

**Fig. S8.**
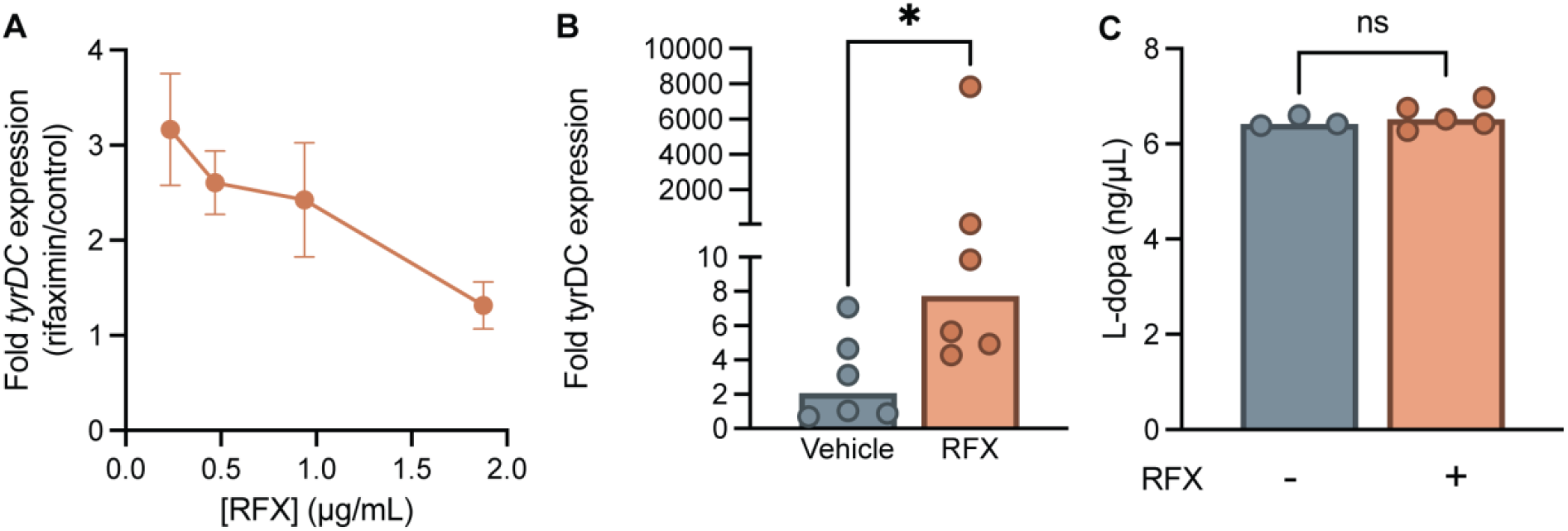
Rifaximin increases *tyrDC* expression without altering L-dopa absorption. (A) Fold *tyrDC* expression, as assessed by reverse transcription quantitative PCR for tyrDC relative to the housekeeping gene recA in WT *E. faecalis* grown to mid-exponential phase, then treated acutely with RFX for 15 minutes. (B) Fold *tyrDC* expression in colon contents collected from mice monocolonized with WT *E. faecalis* for two weeks, followed by 1 day treatment with either RFX (1.2 g/L in 0.5% hypromellose drinking water) or vehicle (0.5% hypromellose drinking water). (C) Whole blood L-dopa 30 minutes after gavage with L-dopa + carbidopa (10/3 mg/kg) for GF mice monocolonized with *E. faecalis,* followed by one day of treatment with either RFX or vehicle. Dots and connecting lines represent means; error bars represent the standard error of the mean. (B,C) Dots are samples from individual mice, lines are medians. Statistics: n.s. = *p*>0.05, \**p*<0.05. (B,C) Wilcoxon rank-sum test. *n*=3-6 mice/group.

**Fig. S9.**
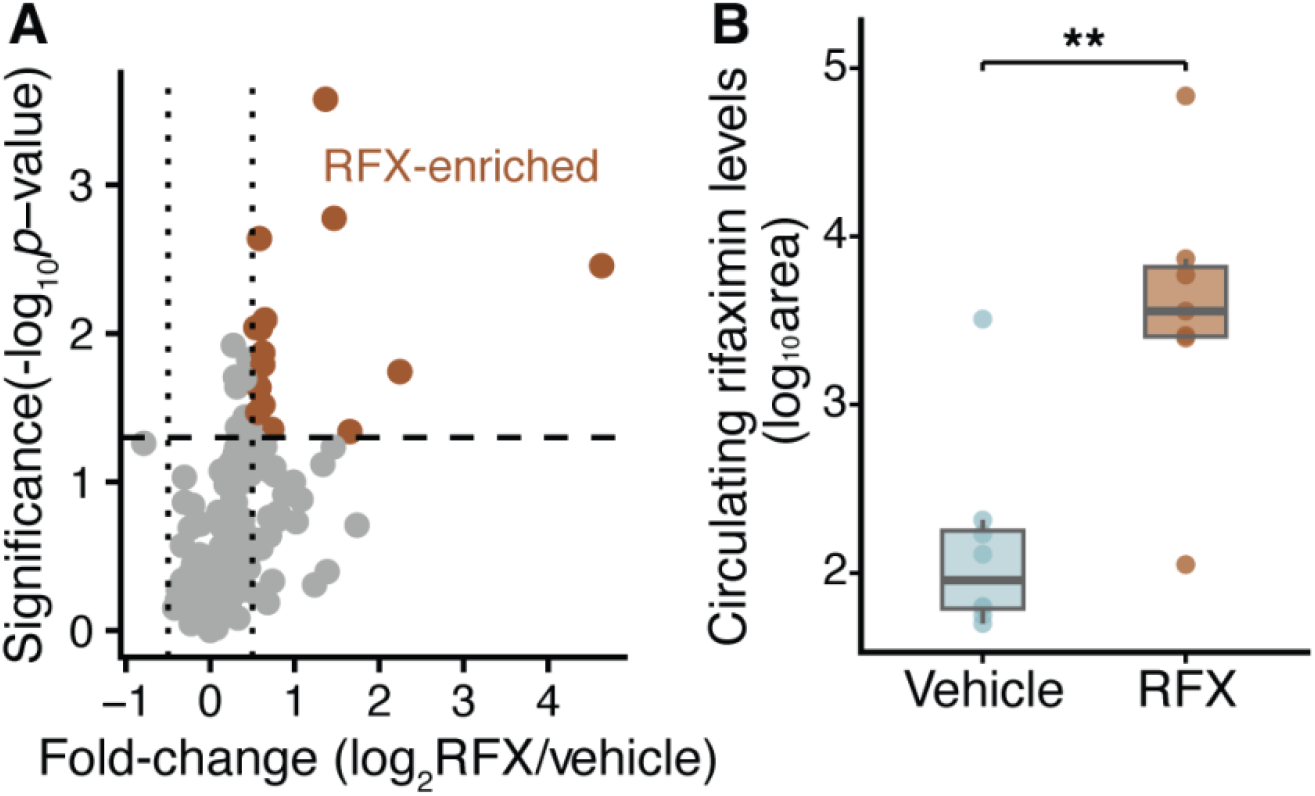
Rifaximin alters circulating metabolites in mice. **(A)** Volcano plot of differentially abundant metabolites where grey points are not significant, and gold points are enriched for RFX-treated mice. **(B)** Abundance of circulating RFX in whole blood. Statistics: \*\**p*<0.01, (A)Two-tailed Welch’s *t*-tests; (B) Wilcoxon rank-sum test. *n*=6-7 mice/group.

**Fig. S10.**
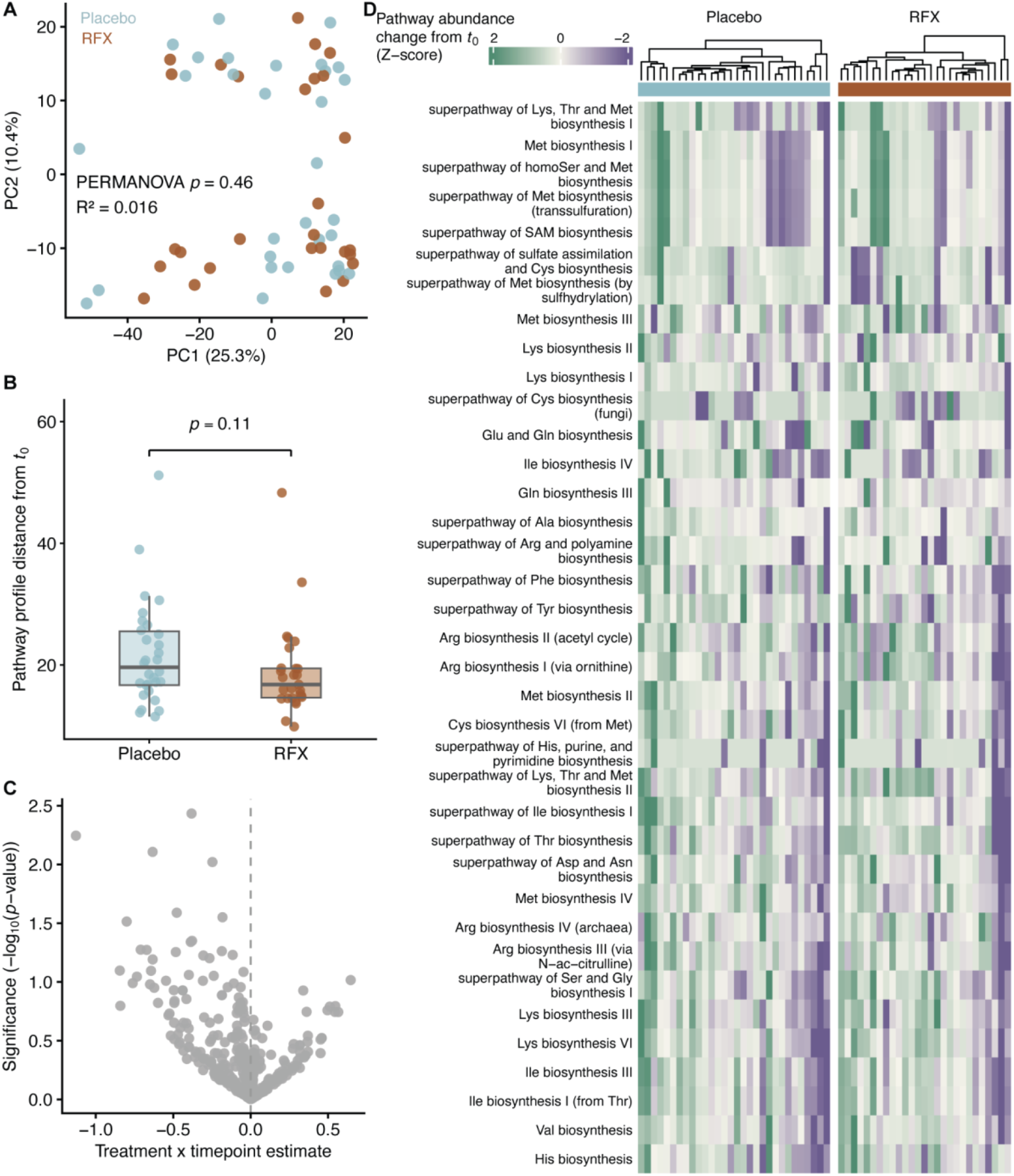
Rifaximin treatment in humans does not alter microbial amino acid biosynthesis pathways. (A) Principal components analysis (PCA) of centered log ratio normalized microbial pathway abundances. PERMANOVA for treatment after either placebo or rifaximin (RFX) (*t_1_* timepoint) in people with PD (PwPD). (B) Pathway profile Aitchison distance at *t_1_* relative to *t_0_* for placebo and RFX. (C) Differential longitudinal changes in microbial pathways for *t_1_* relative to *t_0_* when comparing across treatment arms (Placebo versus RFX). Grey dots represent pathways that are not significantly different for the treatment * timepoint interaction term (FDR > 0.2). (D) Participant-level changes in amino acid biosynthesis pathways from pre-treatment (*t_0_*) to post-treatment (*t_1_*). Dots represent either individual samples (A), changes in an individual patient over time (B), or pathway estimates given the statistical test. Boxes show the median and interquartile range, with whiskers extending to 1.5 × the interquartile range. Statistics: n.s. = *p*>0.05, PERMANOVA for treatment arm (A), Wilcoxon rank-sum test (B), linear mixed-effects model for treatment x timepoint interaction with participant as a random intercept (C), Z-score plotted across study participants for each pathway (D).

**Fig. S11.**
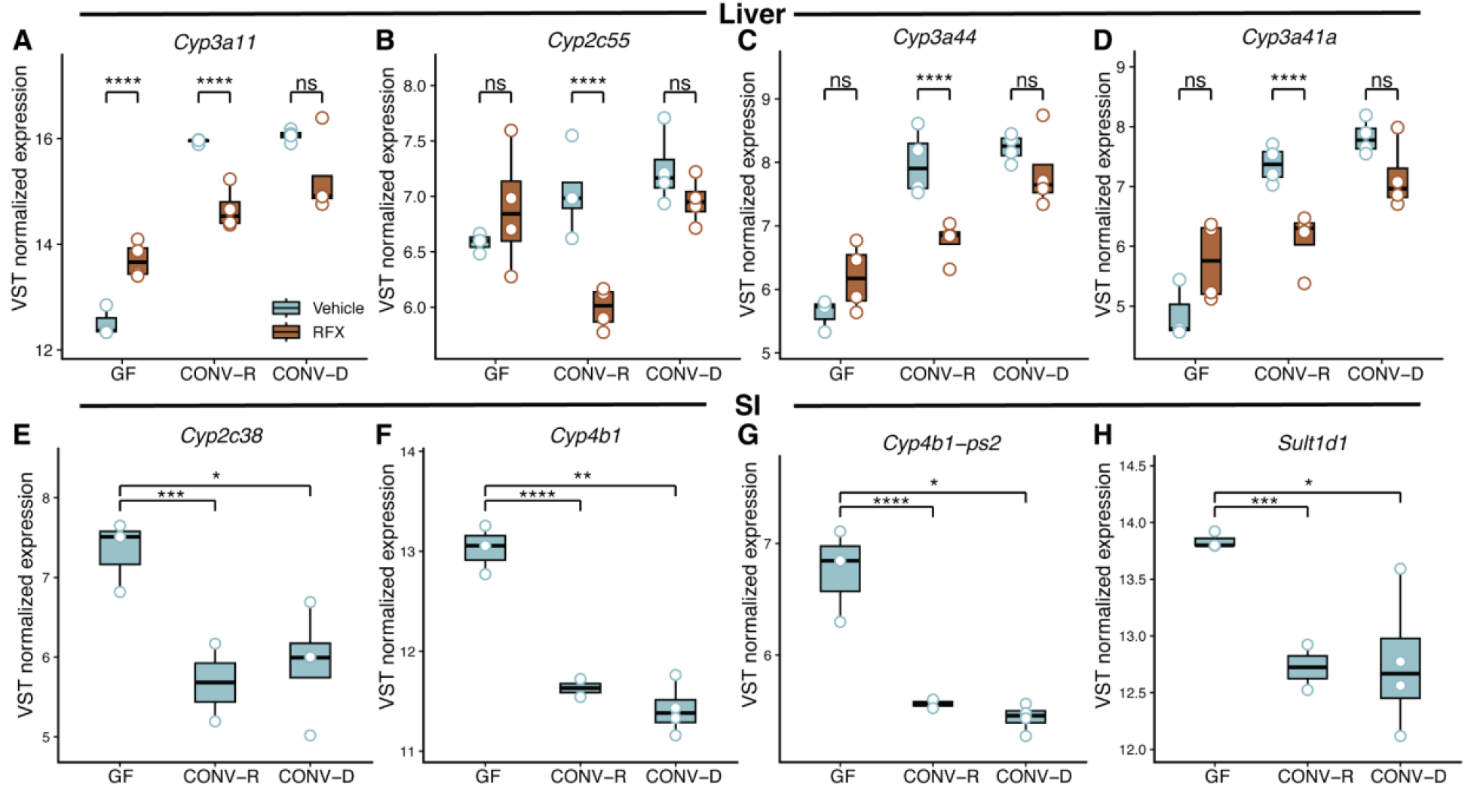
Rifaximin-responsive and microbiota-associated xenobiotic metabolism genes. Expression of xenobiotic metabolism genes in the liver and small intestine. Expression of **(A)** *Cyp3a11,* **(B)** *Cyp2c55,* **(C)** *Cyp3a44,* and **(D)** *Cyp3a41a* in liver from GF, CONV-R, and CONV-D RFX- and vehicle-treated mice. Expression of **(E)** *Cyp2c38,* **(F**) *Cyp4b1,* **(G)** *Cyp4b1-ps2,* and **(H)** *Sult1d1* in the small intestine (SI) of vehicle-treated mice, comparing GF, CONV-R, and CONV-D mice. Dots represent variance-stabilized (VST) normalized RNA-seq expression per sample. Boxes show the median and interquartile range, with whiskers extending to 1.5 × the interquartile range; individual points represent individual mice and are horizontally aligned within each group. Statistics: n.s. = *p*>0.05, \**p*<0.05, \*\*\**p*<0.001, \*\*\*\**p*<0.0001, DESeq2 negative-binomial generalized linear models with Wald tests. *P* values were adjusted for multiple comparisons using the Benjamini–Hochberg method.

